# Dynamic risk prediction of moderate and severe COPD exacerbations in primary care using routinely collected claims data: development and internal validation of machine learning models

**DOI:** 10.64898/2026.12.16.26370620

**Authors:** Attila Imre, Janos G Pitter, Judit Tittmann, Agnes Nagy, Sandor Kovacs, Job FM van Boven, Przemyslaw Kardas, Irene Mommers, Kornel Gyula Arki, Marcell Csanadi, Tamas Agh

## Abstract

**Introduction:** Dynamic risk prediction of acute exacerbations of chronic obstructive pulmonary disease (AECOPD) may support proactive patient prioritisation and early warning in primary care. This study aimed to develop and internally validate machine learning (ML)-based models for short-term AECOPD risk prediction using routinely collected healthcare data.

**Methods:** This retrospective study used nationwide Hungarian health insurance claims data (2008-2024) linked to meteorological and air quality data. COPD patients aged ≥40 years and a history of AECOPD were included. Using daily landmarking, four XGBoost models incorporating 66 predictors were developed to predict severe and moderate-only AECOPD over 7- and 30-day horizons. Data were partitioned at the patient level into training (60%), calibration (15%) and test (25%) datasets. Predictive performance, predictor contributions, monthly risk stratification and temporal risk dynamics were evaluated.

**Results:** Overall, 14,407 patients contributed 18,564,364 eligible patient-days. The area under the receiver operating characteristic curve (AUROC) values of the models were 0.735-0.762 in the test dataset, with predicted to observed risk ratios of 1.00-1.04 and calibration slopes of 0.99-1.01. Exacerbation history, disease course and healthcare utilisation were the main contributors to predictions, whereas medication adherence and environmental predictors accounted for 1.5-3.8% and 2.4-7.8% of total mean absolute Shapley additive explanations (SHAP) values, respectively. Observed 30-day risk of any AECOPD differed ninefold between the very high- and low-risk categories (32.9% versus 3.5%). The high- and very high-risk categories comprised approximately 20% of patient-months but captured 47.5% of outcome-positive patient-months. Mean predicted risks declined following exacerbations but did not increase appreciably during the seven days preceding an event.

**Conclusion:** Claims-based dynamic risk prediction may support proactive patient prioritisation in primary care; however, additional clinical data may be needed for early warning of impending AECOPD. Temporal and external validation and prospective evaluation of clinical utility are warranted before implementation.

## Introduction

Acute exacerbations of chronic obstructive pulmonary disease (AECOPD) are major contributors to the clinical and economic burden of the disease^1^. They impair health-related quality of life, accelerate lung function decline, and increase healthcare utilisation and mortality, particularly when hospitalisation is required^1–5^. Early recognition and treatment improve clinical outcomes, with each day of earlier treatment initiation reducing recovery time by approximately half a day^6^. However, AECOPD management often remains reactive. Timely identification of patients at increased risk of exacerbations may offer opportunities for earlier intervention and prevention^1^,^7^. Given the central role of primary care in COPD management and its limited resources for structured follow-up^8^, a key challenge is to determine which patients should be prioritised for proactive clinical intervention and when.

Risk prediction models may support proactive patient management through individualised risk assessment. Systematic reviews have highlighted limitations of existing models, including reliance on limited clinical measurements (e.g. spirometry or symptom questionnaires), long prediction horizons, single baseline assessments, inadequate reporting of calibration and limited external validation^9^,^10^. Machine learning (ML) approaches can incorporate diverse predictors and capture complex, non-linear relationships^11^. Although models based on routinely collected healthcare data have been developed^12^,^13^, evidence supporting their use for dynamic, short-term risk prediction remains limited^11^,^14^. Dynamic risk prediction could serve two distinct clinical purposes: risk-based prioritisation of patients for proactive clinical intervention and early warning of impending exacerbations. While early warning has primarily been investigated using symptom-based and physiological telemonitoring^11^,^15^, the potential of routinely collected healthcare data to support these applications remains poorly understood.

Exacerbation history is one of the strongest predictors of future AECOPD, with risk peaking shortly after an exacerbation and gradually declining over subsequent months^4^,^16^,^17^. Medication adherence to inhaled maintenance therapies, rescue medication use, seasonal and meteorological conditions, and air pollution have also been associated with AECOPD risk^18–22^. However, evidence regarding their relative contribution to dynamic, short-term risk prediction beyond established predictors is limited. Alongside discrimination and calibration, model explainability is important for understanding predictor contributions and supporting the clinical interpretation of ML-based risk estimates^23^,^24^.

This study aimed to develop and internally validate ML-based dynamic risk prediction models for moderate and severe AECOPD over 7- and 30-day prediction horizons in patients with COPD and a history of exacerbations, using nationwide Hungarian health insurance claims data linked to meteorological and air quality data. Further objectives were to (i) assess the relative contribution of individual predictors and predictor groups, including medication adherence and environmental factors; (ii) evaluate risk stratification for proactive patient prioritisation in primary care; and (iii) assess the early warning potential of the models by investigating whether predicted risk increases in the days preceding an exacerbation.

## Methods

### Study design and data source

This retrospective study developed and internally validated ML-based dynamic risk prediction models for AECOPD using daily landmarking (Fig. 1). Nationwide longitudinal claims data from the National Health Insurance Fund of Hungary (NEAK) covering January 2008 to December 2024 included hospital admissions and outpatient encounters with ICD-10 diagnoses, pharmacy dispensings with ATC codes, dispensing dates and quantities of medications dispensed, and demographic and mortality data. County-level meteorological data were obtained from the Open-Meteo historical reanalysis archive^25^ and PM2.5 data from the Copernicus Atmosphere Monitoring Service (CAMS)^26^, and linked to healthcare records by county of residence.

**Figure 1.**
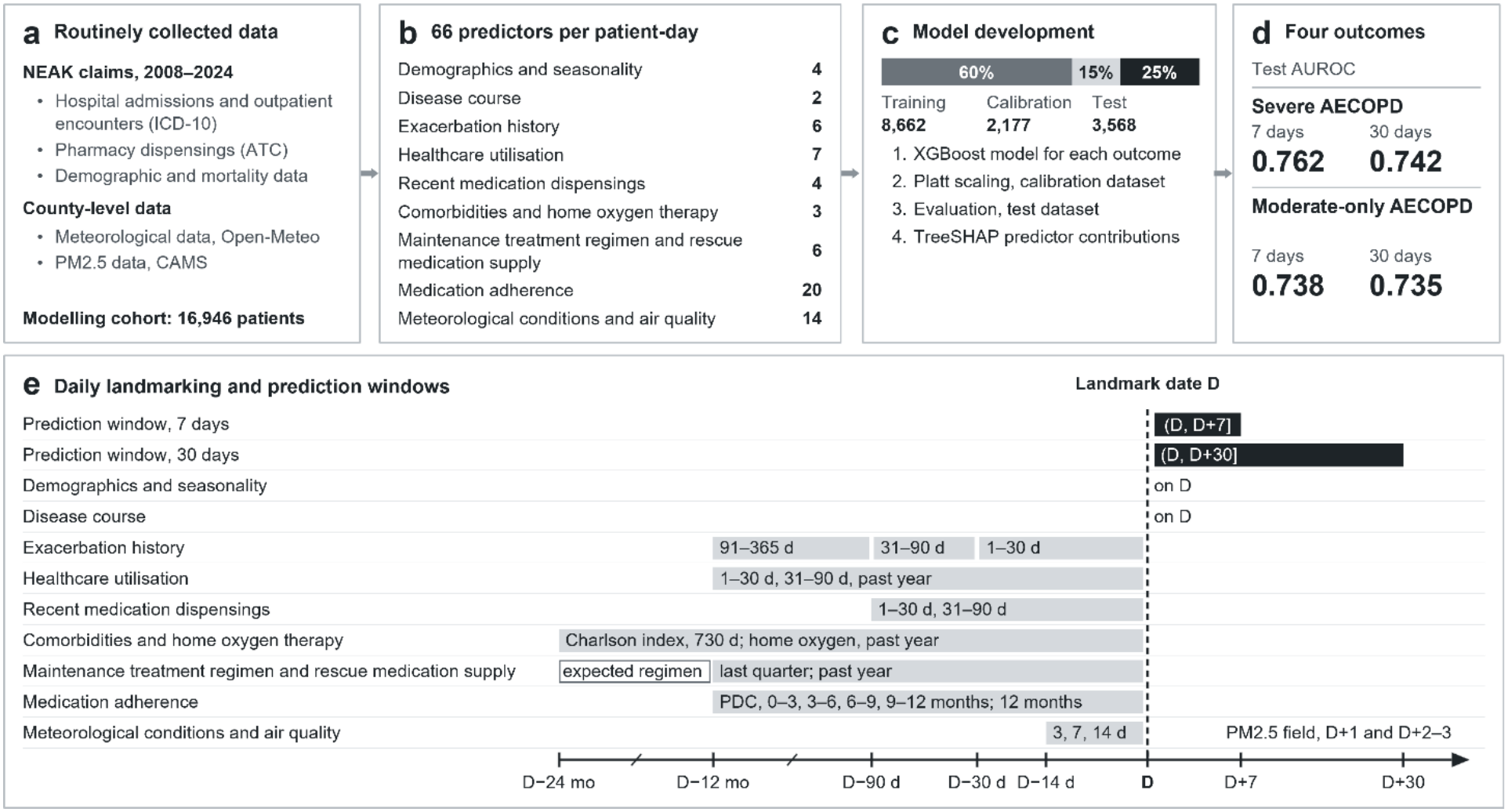
Study overview. a, Routinely collected data sources. b, The 66 predictors computed for every patient-day, by group, with the number of predictors in each. c, Development: people (not days) were assigned by a fixed hash to training, calibration and test groups; one XGBoost model per outcome, Platt scaling on the calibration people, evaluation on the test people and TreeSHAP explanations. d, The four outputs with their test AUROC. e, One landmark: on prediction day D the model sees only records dated before D (look-back windows shown, not to scale) and predicts events in (D, D+7] and (D, D+30]. AECOPD, acute exacerbation of chronic obstructive pulmonary disease; ATC, Anatomical Therapeutic Chemical classification; AUROC, area under the receiver operating characteristic curve; CAMS, Copernicus Atmosphere Monitoring Service; COPD, chronic obstructive pulmonary disease; D, landmark date; d, days; ICD-10, International Classification of Diseases, 10th revision; mo, months; NEAK, National Health Insurance Fund of Hungary; PDC, proportion of days covered; PM2.5, fine particulate matter with an aerodynamic diameter of 2.5 µm or less; SHAP, Shapley additive explanations; XGBoost, extreme gradient boosting

### Cohort selection

Patients with COPD were identified based on a primary diagnosis of COPD (ICD-10 J44 or J43, except J43.0) recorded at two or more outpatient encounters, or at one outpatient visit and one hospital admission. The date of the first recorded COPD diagnosis was defined as the index date. Patients were required to have at least two dispensings of inhaled maintenance medications for COPD on or after the index date, including long-acting muscarinic antagonists (LAMAs), long-acting beta_2_-agonists (LABAs) and inhaled corticosteroids (ICS), as monotherapies or in combination, at least one other than ICS monotherapy. Patients with prior long-acting bronchodilator dispensings (excluding LABA/ICS combinations due to their potential use in asthma), COPD diagnoses before 1 January 2015, or inconsistencies in sex, birth date or death date across records for the same patient were excluded. These criteria identified patients with newly recorded and treated COPD from 2015 onwards.

Modelling cohort eligibility required (i) age ≥40 years; (ii) confirmed COPD, defined by the second qualifying outpatient encounter or the date when both a qualifying outpatient encounter and hospital admission had been recorded, whichever occurred first; (iii) at least one recorded AECOPD 7-365 days before cohort entry; (iv) no recorded AECOPD within the six days before cohort entry; and (v) survival to cohort entry before 31 December 2024. Patients were followed from the first date meeting all criteria (t0) until death or 31 December 2024, whichever occurred first.

### Daily landmarking and prediction windows

The unit of analysis was the patient-day, with each calendar day (D) considered a potential landmark date (i.e., a date on which an individual patient’s risk of subsequent exacerbations could be estimated using previously recorded data). Eligible patient-days occurred on or after modelling cohort entry (t0), at least 365 days after COPD confirmation to ensure a complete 12-month look-back period, and outside ongoing AECOPD episodes. Healthcare-derived predictors were calculated using records dated before D, and outcomes were assessed within the subsequent prediction window (D, D+h], where h was 7 or 30 days. The last eligible landmark date was 1 December 2024 to ensure a complete 30-day observation window before the end of the study period (Supplementary Fig. 1).

### Outcomes

AECOPD definitions were adapted from previously published studies using routinely collected healthcare data^27–29^. A severe AECOPD was defined as an acute hospital admission with either (i) a primary diagnosis of COPD with acute lower respiratory infection (ICD-10 J44.0) or acute exacerbation (J44.1), or (ii) a primary diagnosis of COPD or emphysema (J44 or J43, excluding J43.0) with a concomitant diagnosis of pneumonia (J12-J18) or respiratory failure (J96). A moderate AECOPD was defined as an outpatient dispensing of a systemic corticosteroid (ATC H02AB) and/or an antibiotic commonly used for respiratory tract infections (ATC J01AA, J01CA, J01CR, J01DC, J01FA or J01MA) on a prescription carrying a respiratory diagnosis (ICD-10 J00-J99), using the dispensing date as the event date. Consecutive events of the same severity occurring within 10 days were merged into a single AECOPD episode^27^. Moderate events followed by a severe event within 10 days were merged and classified as a severe AECOPD episode. Relevant medication codes are listed in Supplementary Table 2.

Episode end dates were defined as 10 days after the event date for moderate AECOPD and 10 days after hospital discharge for severe AECOPD. For severe episodes, acute hospital admissions with a primary diagnosis of COPD were eligible for linkage if the event date fell between 10 days before admission and 10 days after discharge. Where multiple admissions were eligible, the admission closest to the event date was selected, using the latest discharge date to resolve ties. If no corresponding admission was identified, the episode end date was defined as 10 days after the event date. The 10-day interval was used to minimise double counting of exacerbations^27^. All patient-days from episode start to end, inclusive, were excluded from risk prediction.

Four binary outcomes were modelled, comprising two mutually exclusive outcomes over each of the 7- and 30-day prediction horizons: (i) at least one severe AECOPD and (ii) at least one moderate AECOPD without any severe AECOPD (moderate-only AECOPD).

### Predictors

Sixty-six predictors were computed for each eligible patient-day from routinely collected healthcare, calendar, meteorological and air quality data. Predictors were selected in consultation with primary care experts (TA, JT, PK), considering previous evidence, clinical relevance and data availability. They were classified into nine groups: demographics and seasonality, disease course, exacerbation history, healthcare utilisation, recent medication dispensings, comorbidities and home oxygen therapy, maintenance treatment regimen and rescue medication supply, medication adherence, and meteorological conditions and air quality (Fig. 1b). Comorbidities were assessed using the Quan–Charlson comorbidity index, excluding the chronic lung disease item^30^, and medication adherence using the proportion of days covered (PDC)^31^. Detailed predictor definitions, units, and calculation rules are provided in Supplementary Table 3.

### Model development

Patients were allocated to training (60%), calibration (15%) or test (25%) datasets using deterministic hashing (SHA-256), ensuring patient-level separation. A separate XGBoost model^32^ was developed for each outcome using all eligible training patient-days and all 66 predictors, without additional feature selection or imputation. Hyperparameters were fixed following a prespecified comparison of six candidate configurations during earlier model development (Supplementary Table 4). Predicted probabilities were recalibrated using Platt scaling exclusively on the calibration dataset^33^. Model performance was subsequently evaluated using the test dataset.

### Evaluation

Model performance was evaluated in the test dataset using the area under the receiver operating characteristic curve (AUROC), average precision, scaled Brier score, ratio of mean predicted to observed risk, calibration-in-the-large, calibration slope and calibration plots by risk decile. Confidence intervals (95% CIs) were estimated using 1,000 patient-level bootstrap replicates to account for within-patient correlation. High-risk patient-days were evaluated using event rates, proportions of outcome-positive patient-days captured and lift (event rate relative to the overall rate) among the top 1%, 5%, 10% and 20% by predicted risk. For 7-day outcomes, we also assessed the proportion of event windows containing at least one high-risk patient-day. Subgroup discrimination was assessed by sex, age, severe AECOPD history within the preceding 12 months, time since the last episode, home oxygen therapy, expected inhaled maintenance therapy and calendar period. Exploratory decision curve analysis assessed potential clinical utility across risk thresholds^34^.

### Monthly risk stratification

To explore patient prioritisation in primary care, 30-day risks were estimated on eligible first days of calendar months for severe, moderate-only and any AECOPD (sum of both predicted probabilities). The 50th, 80th and 95th percentiles among calibration patient-months defined four risk categories (low, medium, high and very high), applied unchanged to the test dataset. Evaluation included observed and mean predicted risks, rate ratios relative to the low-risk category, proportions of outcome-positive patient-months captured, and transitions between categories in consecutive months. 95% CIs were estimated using 1,000 patient-level bootstrap replicates.

### Explainability and risk dynamics

Predictor contributions were assessed using TreeSHAP^35^ on the log-odds scale for 2,000 randomly sampled test patient-days per model (fixed random seed). Contributions were summarised using mean absolute SHAP values for individual predictors and their sums within predictor groups, and visualised using beeswarm and dependence plots.

Observed and predicted risks were compared by time since the last AECOPD episode ended. Early warning potential was assessed by examining mean predicted risks during the seven days preceding an event, using complete 7-day event windows.

### Software and reporting standards

Analyses were performed using Python 3.12.10 with XGBoost 3.4.1, scikit-learn 1.8.0, SHAP 0.54.1, pandas 2.3.3 and NumPy 2.4.0. The study is reported in accordance with the TRIPOD+AI reporting guideline^36^ (Supplementary Table 1).

### Ethics approval

The study was conducted in accordance with the Declaration of Helsinki and was approved by the Hungarian Scientific and Research Ethics Committee (ETT TUKEB; approval number BM/29748-3/2025).

## Results

### Study population

Of the 123,601 patients identified with COPD in the nationwide claims database, 20,145 met the eligibility criteria for newly recorded and treated COPD. A total of 49 patients were excluded due to inconsistencies in sex, birth date or death date across records for the same patient, resulting in a COPD cohort of 20,096 patients. Of these, 16,946 patients met the eligibility criteria for the modelling cohort (Supplementary Fig. 1).

Of the 16,946 patients in the modelling cohort, 14,407 contributed at least one eligible landmark day, resulting in 18,564,364 eligible patient-days after 292,161 patient-days falling within AECOPD episodes were excluded (Supplementary Fig. 1). The training, calibration and test datasets comprised 8,662, 2,177 and 3,568 patients, respectively. At their first eligible landmark day the median age of patients was 66 years (IQR 59-72), 50.5% were female, 35.1% had experienced at least one severe AECOPD episode and 63.4% at least one moderate AECOPD episode ending within the preceding 12 months, and 17.7% had received home oxygen therapy. Patient characteristics and outcome frequencies were similar across the training, calibration and test datasets (Table 1). In the test dataset, the proportion of patient-days with a severe AECOPD within the subsequent 7 and 30 days was 0.50% and 1.97%, respectively. The corresponding proportions for moderate-only AECOPD were 1.48% and 5.74%.

**Table 1.**
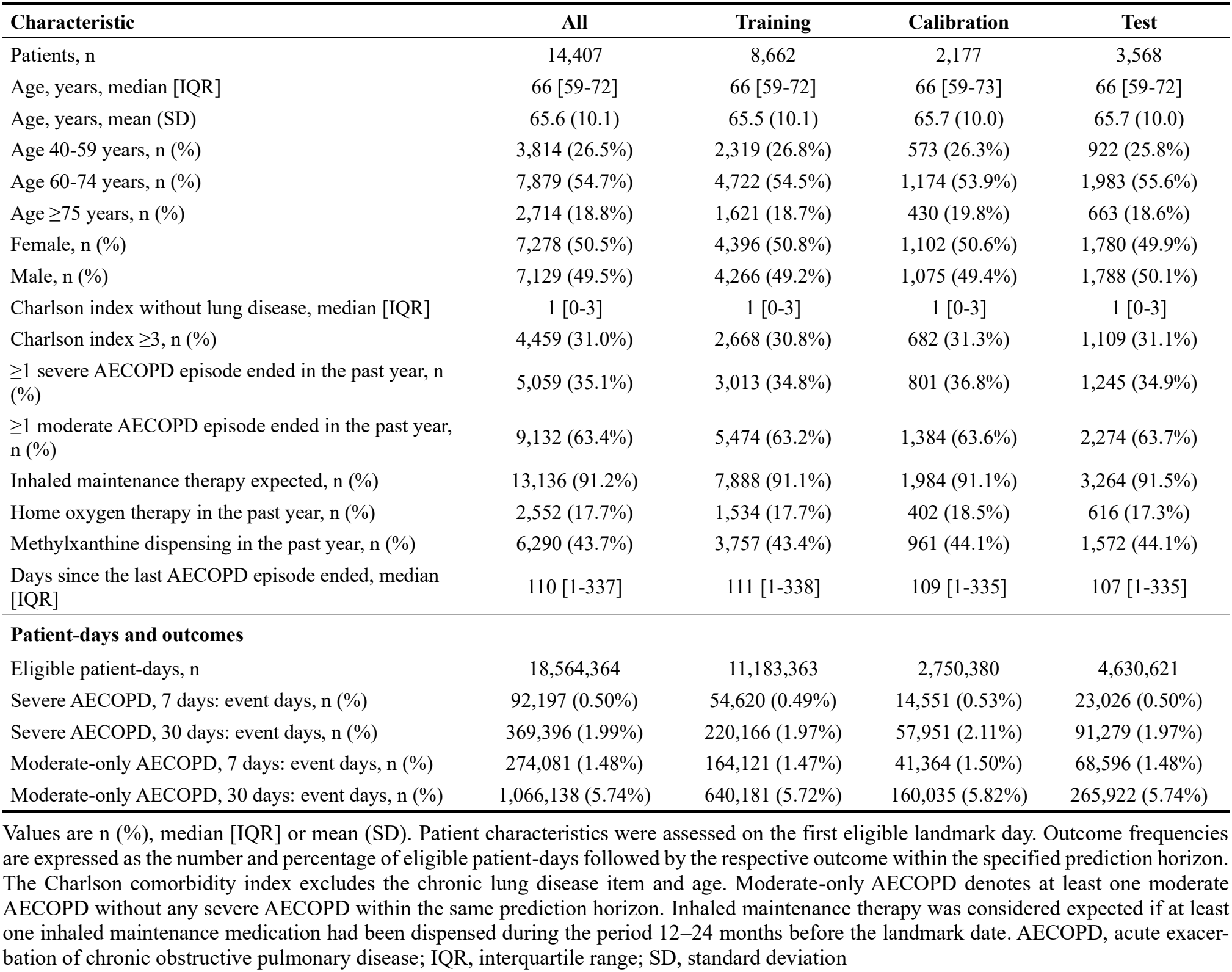
Patient characteristics and outcome frequencies in the training, calibration and test datasets.

### Model performance

In the test dataset (4.63 million patient-days), the AUROC was 0.762 (95% CI 0.750-0.775) for the prediction of a severe AECOPD within 7 days and 0.742 (0.731-0.753) within 30 days. For a moderate-only AECOPD, the corresponding AUROCs were 0.738 (0.728-0.747) and 0.735 (0.725-0.745) (Table 2; Fig. 2a). Average precision was substantially higher than the corresponding baseline event rate for all four models, ranging from 3.4 to 8.2 times the baseline event rate (Fig. 2b).

**Figure 2.**
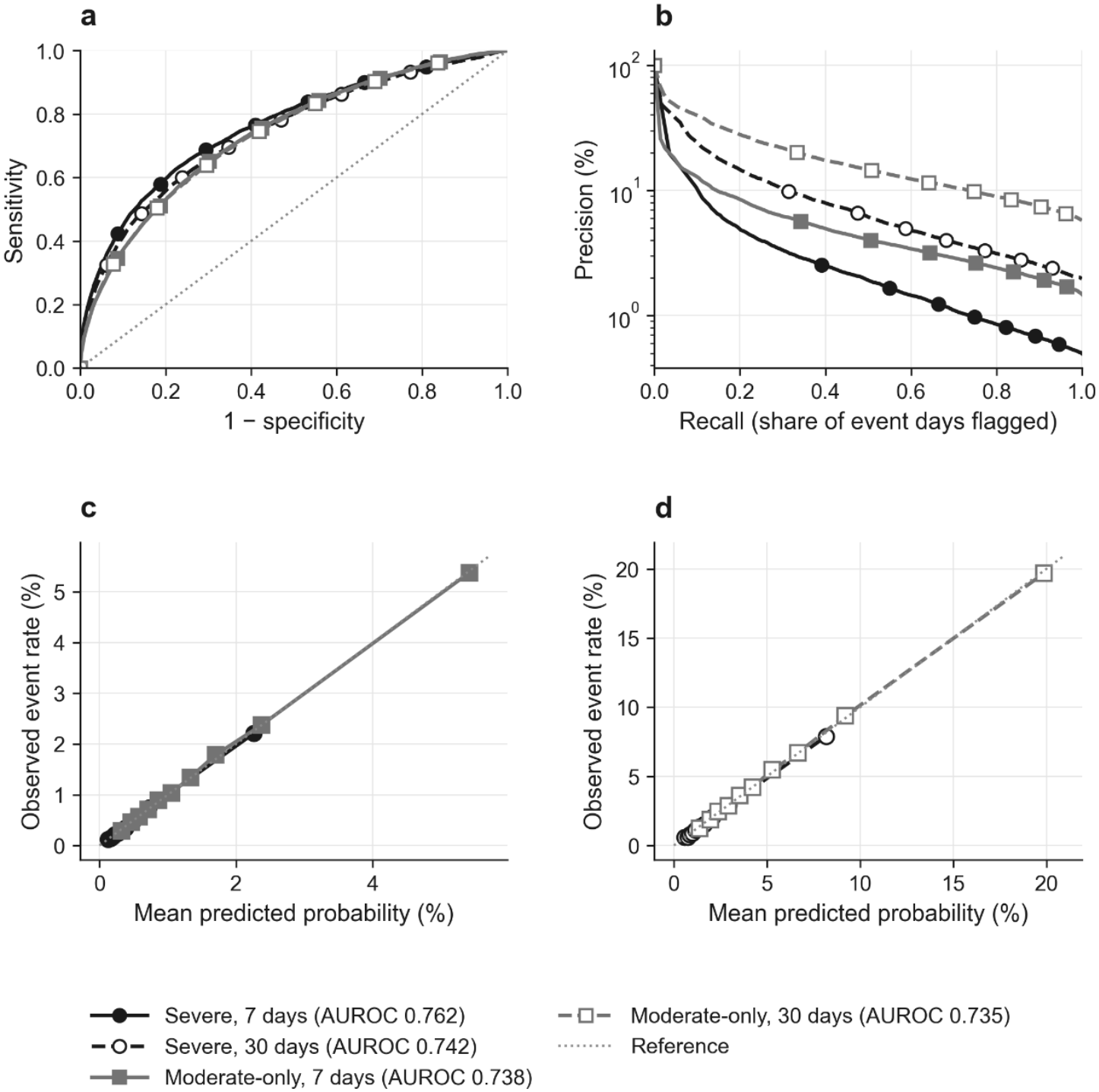
Discrimination and calibration of the four AECOPD prediction models in the test dataset. a, Receiver operating characteristic curves. b, Precision–recall curves (logarithmic precision axis); the base rate is the event rate per patient-day. c, d, Calibration by decile of predicted risk for the 7-day (c) and 30-day (d) models after Platt scaling; each point is one tenth of test days. Circles represent severe AECOPD and squares represent moderate-only AECOPD; solid and dashed lines represent 7- and 30-day prediction horizons, respectively. AECOPD, acute exacerbation of chronic obstructive pulmonary disease; AUROC, area under the receiver operating characteristic curve

**Table 2.**
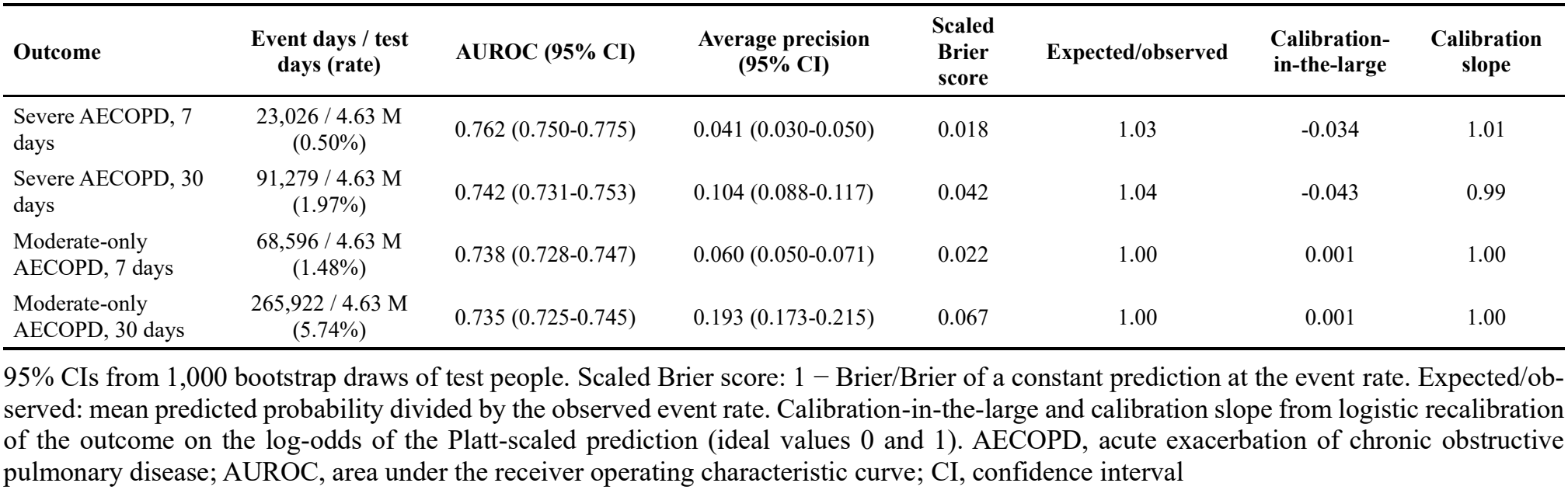
Predictive performance of the four AECOPD models in the test dataset.

| **Outcome** | **Event days / test days (rate)** | **AUROC (95% CI)** | **Average precision (95% CI)** | **Scaled Brier score** | **Expected/observed** | **Calibration-in-the-large** | **Calibration slope** |
|---|---|---|---|---|---|---|---|
| Severe AECOPD, 7 days | 23,026 / 4.63 M (0.50%) | 0.762 (0.750-0.775) | 0.041 (0.030-0.050) | 0.018 | 1.03 | -0.034 | 1.01 |
| Severe AECOPD, 30 days | 91,279 / 4.63 M (1.97%) | 0.742 (0.731-0.753) | 0.104 (0.088-0.117) | 0.042 | 1.04 | -0.043 | 0.99 |
| Moderate-only AECOPD, 7 days | 68,596 / 4.63 M (1.48%) | 0.738 (0.728-0.747) | 0.060 (0.050-0.071) | 0.022 | 1.00 | 0.001 | 1.00 |
| Moderate-only AECOPD, 30 days | 265,922 / 4.63 M (5.74%) | 0.735 (0.725-0.745) | 0.193 (0.173-0.215) | 0.067 | 1.00 | 0.001 | 1.00 |

95% CIs from 1,000 bootstrap draws of test people. Scaled Brier score: 1 − Brier/Brier of a constant prediction at the event rate. Expected/observed: mean predicted probability divided by the observed event rate. Calibration-in-the-large and calibration slope from logistic recalibration of the outcome on the log-odds of the Platt-scaled prediction (ideal values 0 and 1). AECOPD, acute exacerbation of chronic obstructive pulmonary disease; AUROC, area under the receiver operating characteristic curve; CI, confidence interval

After Platt scaling, the ratio of mean predicted to observed risk ranged from 1.00 to 1.04 and calibration slopes from 0.99 to 1.01, indicating good overall calibration. Predicted and observed risks showed close agreement across deciles of predicted risk (Fig. 2c, d). Scaled Brier scores ranged from 0.018 to 0.067 (Table 2). Across subgroups, AUROCs ranged from 0.65 to 0.79. Discrimination of the severe AECOPD models was lowest among patient-days without a severe AECOPD episode in the preceding 12 months or more than 90 days after the end of the last AECOPD episode. Discrimination was broadly comparable between the 2016-2019 and 2022-2024 calendar periods (e.g. AUROC of 0.772 versus 0.754 for the 7-day severe AECOPD model) (Supplementary Fig. 2).

### Identification of high-risk patient-days

The 10% of test patient-days with the highest predicted risk of severe AECOPD within 7 days had an event rate of 2.21% compared with 0.50% in the overall test dataset and accounted for 44.5% of all outcome-positive patient-days for this outcome, corresponding to a 4.4-fold higher event rate (Table 3). For the other three outcomes, the top 10% of patient-days ranked by predicted risk captured between 34.3% and 40.1% of all outcome-positive patient-days (Table 3).

**Table 3.** Identification of high-risk patient-days across predicted risk thresholds.

| **Outcome** | **Highest-scored share of test days** | **Days flagged** | **Event rate in slice** | **Share of all event days captured** | **Lift** |
|---|---|---|---|---|---|
| **Severe AECOPD, 7 days** | Top 1% | 46,309 | 6.93% | 13.9% | 13.9 |
|  | Top 5% | 231,532 | 3.13% | 31.5% | 6.3 |
|  | Top 10% | 463,072 | 2.21% | 44.5% | 4.4 |
|  | Top 20% | 926,126 | 1.47% | 59.3% | 3.0 |
| **Severe AECOPD, 30 days** | Top 1% | 46,307 | 21.94% | 11.1% | 11.1 |
|  | Top 5% | 231,534 | 11.05% | 28.0% | 5.6 |
|  | Top 10% | 463,065 | 7.90% | 40.1% | 4.0 |
|  | Top 20% | 926,128 | 5.41% | 54.9% | 2.7 |
| **Moderate-only AECOPD, 7 days** | Top 1% | 46,309 | 13.37% | 9.0% | 9.0 |
|  | Top 5% | 231,533 | 7.23% | 24.4% | 4.9 |
|  | Top 10% | 463,063 | 5.38% | 36.3% | 3.6 |
|  | Top 20% | 926,125 | 3.88% | 52.4% | 2.6 |
| **Moderate-only AECOPD, 30 days** | Top 1% | 46,311 | 43.00% | 7.5% | 7.5 |
|  | Top 5% | 231,534 | 25.97% | 22.6% | 4.5 |
|  | Top 10% | 463,071 | 19.67% | 34.3% | 3.4 |
|  | Top 20% | 926,148 | 14.52% | 50.6% | 2.5 |

Capture is the share of all test days followed by the outcome that fall in the slice; lift is the event rate in the slice divided by the overall rate. Capture refers to days, not people or episodes. AECOPD, acute exacerbation of chronic obstructive pulmonary disease

At the event-window level, 47.6% of the 3,449 severe 7-day event windows had at least one patient-day in the top 10% of predicted risk, compared with 38.1% of the 10,122 moderate-only 7-day event windows (Supplementary Table 5). Exploratory decision curve analysis indicated that model-guided patient-day selection provided greater net benefit than strategies of reviewing all or no patient-days across a range of low risk thresholds (Supplementary Fig. 3).

### Relative contribution of predictors

The four models relied mainly on predictors related to exacerbation history, disease course and healthcare utilisation (Figs. 3 and 4; Supplementary Fig. 4). For the severe AECOPD models, the time since the last episode ended was the most important individual predictor: recent exacerbations contributed to higher predicted risk, whereas longer exacerbation-free periods contributed to lower predicted risk. Other important predictors included short-acting beta agonist (SABA) supply, the number of severe AECOPD episodes ending 91-365 days earlier, home oxygen therapy, acute hospital admissions for COPD and other conditions, and methylxanthine use. Outpatient and inpatient care contributed 23.4% and 21.2% of the total mean absolute SHAP values for the severe 7-day and 30-day models, respectively, while maintenance treatment regimen and rescue medication supply contributed 16.9% and 18.2%, respectively.

**Figure 3.**
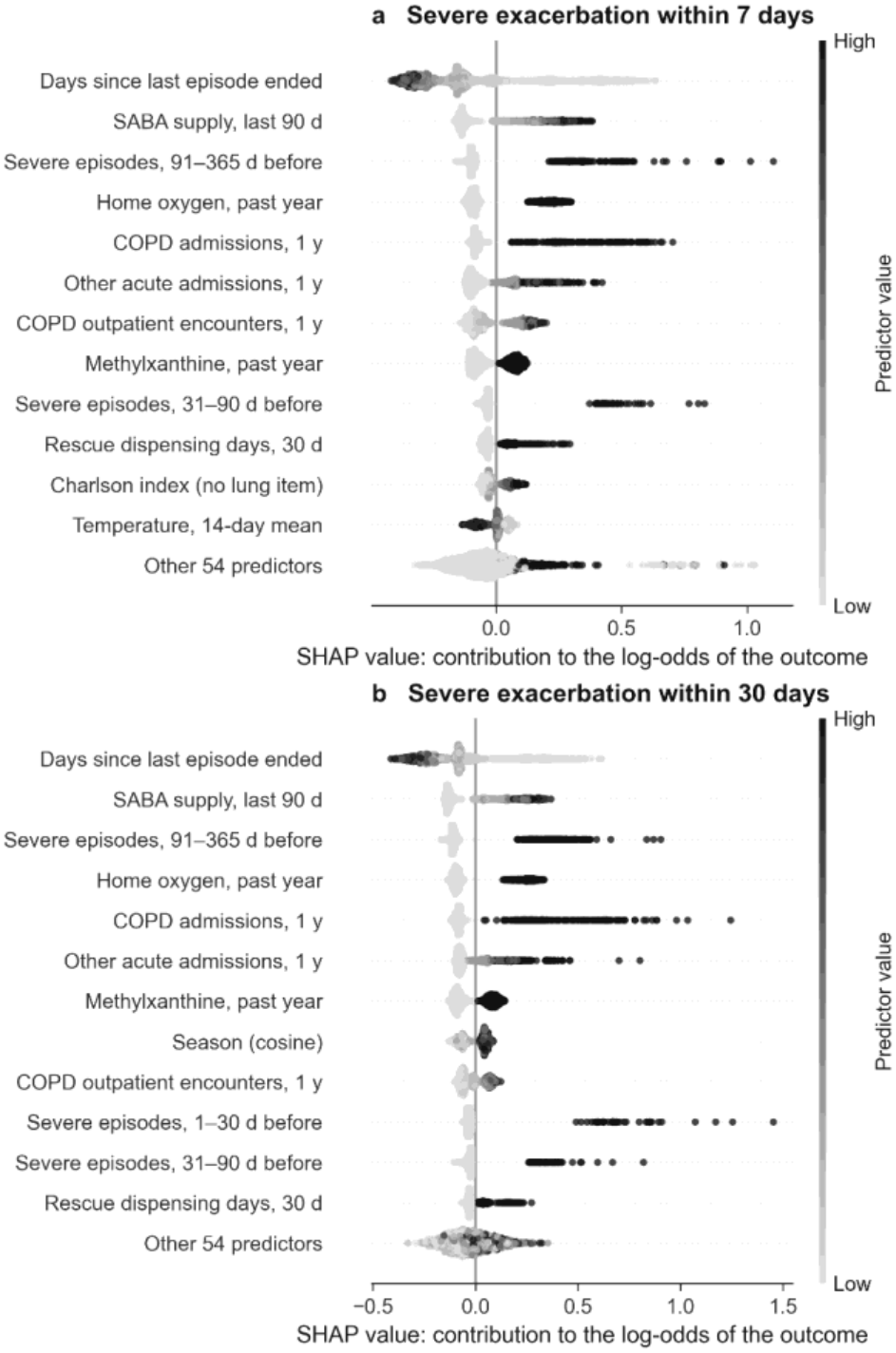
Relative contribution of individual predictors to the severe AECOPD models. SHAP beeswarm plots for severe AECOPD within 7 days (a) and 30 days (b), based on 2,000 randomly sampled test patient-days per model. Each point represents a patient-day, with horizontal position indicating the SHAP contribution to the model’s log-odds output and shading indicating the predictor value (black, high; light grey, low). Predictors are ranked by mean absolute SHAP value, with the contributions of the remaining 54 predictors aggregated in the bottom row. SHAP values describe model predictions rather than causal effects. AECOPD, acute exacerbation of chronic obstructive pulmonary disease; COPD, chronic obstructive pulmonary disease; SABA, short-acting beta_2_-agonist; SHAP, Shapley additive explanations

**Figure 4.**
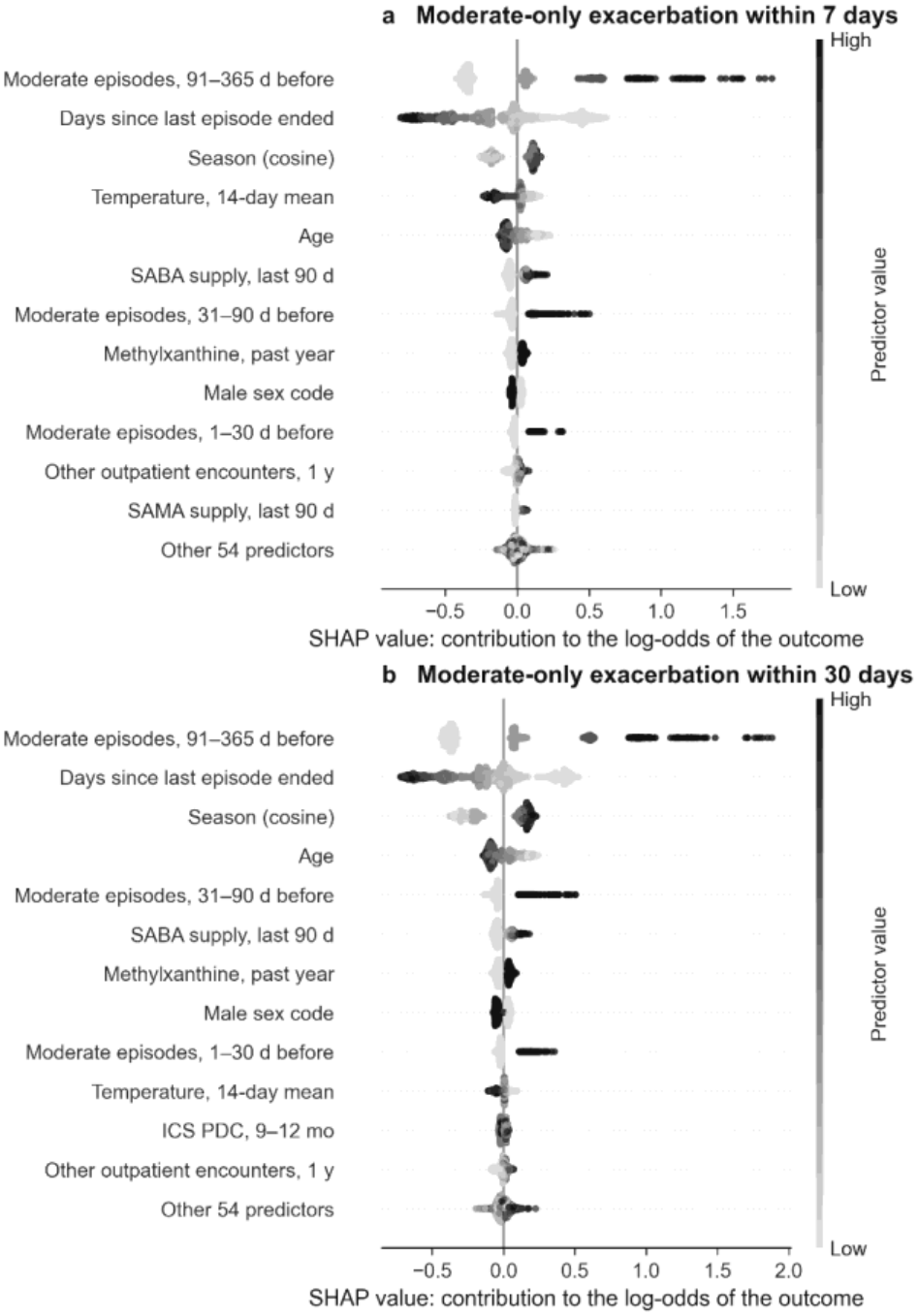
Relative contribution of individual predictors to the moderate-only AECOPD models. SHAP beeswarm plots for moderate-only AECOPD within 7 days (a) and 30 days (b), based on 2,000 randomly sampled test patient-days per model. Each point represents a patient-day, with horizontal position indicating the SHAP contribution to the model’s log-odds output and shading indicating the predictor value (black, high; light grey, low). Predictors are ranked by mean absolute SHAP value, with the contributions of the remaining 54 predictors aggregated in the bottom row. SHAP values describe model predictions rather than causal effects. AECOPD, acute exacerbation of chronic obstructive pulmonary disease; ICS, inhaled corticosteroid; PDC, proportion of days covered; SABA, short-acting beta_2_-agonist; SAMA, short-acting muscarinic antagonist; SHAP, Shapley additive explanations

The moderate-only AECOPD models were primarily influenced by the number of moderate AECOPD episodes in the previous year, time since the last AECOPD episode ended, season and age; exacerbation history accounted for 34.3% and 37.3% of the total mean absolute SHAP values for the 7-day and 30-day models, respectively.

Across the four models, the 20 medication adherence-related predictors collectively accounted for 1.5%-3.8% of the total mean absolute SHAP values, while meteorological conditions and air quality accounted for 2.4%-7.8%. Dispensing-based medication adherence estimates were slightly higher on patient-days with an AECOPD event within the subsequent prediction window than on those without an event in the unadjusted descriptive analysis (Supplementary Fig. 5).

SHAP dependence plots for the 7-day models showed a decreasing contribution to predicted risk with increasing time since the last AECOPD episode ended, with a particularly steep decline over the first 150 days for the severe AECOPD model, and a progressive increase in the contribution to predicted risk with the number of previous AECOPD episodes, while medication adherence-related predictors showed relatively flat patterns and small SHAP contributions (Supplementary Figs. 6 and 7).

### Risk dynamics after and before AECOPD

Observed AECOPD risk was highest immediately after an AECOPD episode ended, remained elevated during the first two weeks and subsequently declined over time (Fig. 5a, b). The observed risk of severe AECOPD within 7 days decreased from 1.96% on the first day after the end of an episode to 0.24% more than one year later. The corresponding risks for moderate-only AECOPD were 4.23% and 0.64%, respectively. Predicted probabilities closely followed these observed temporal patterns.

**Figure 5.**
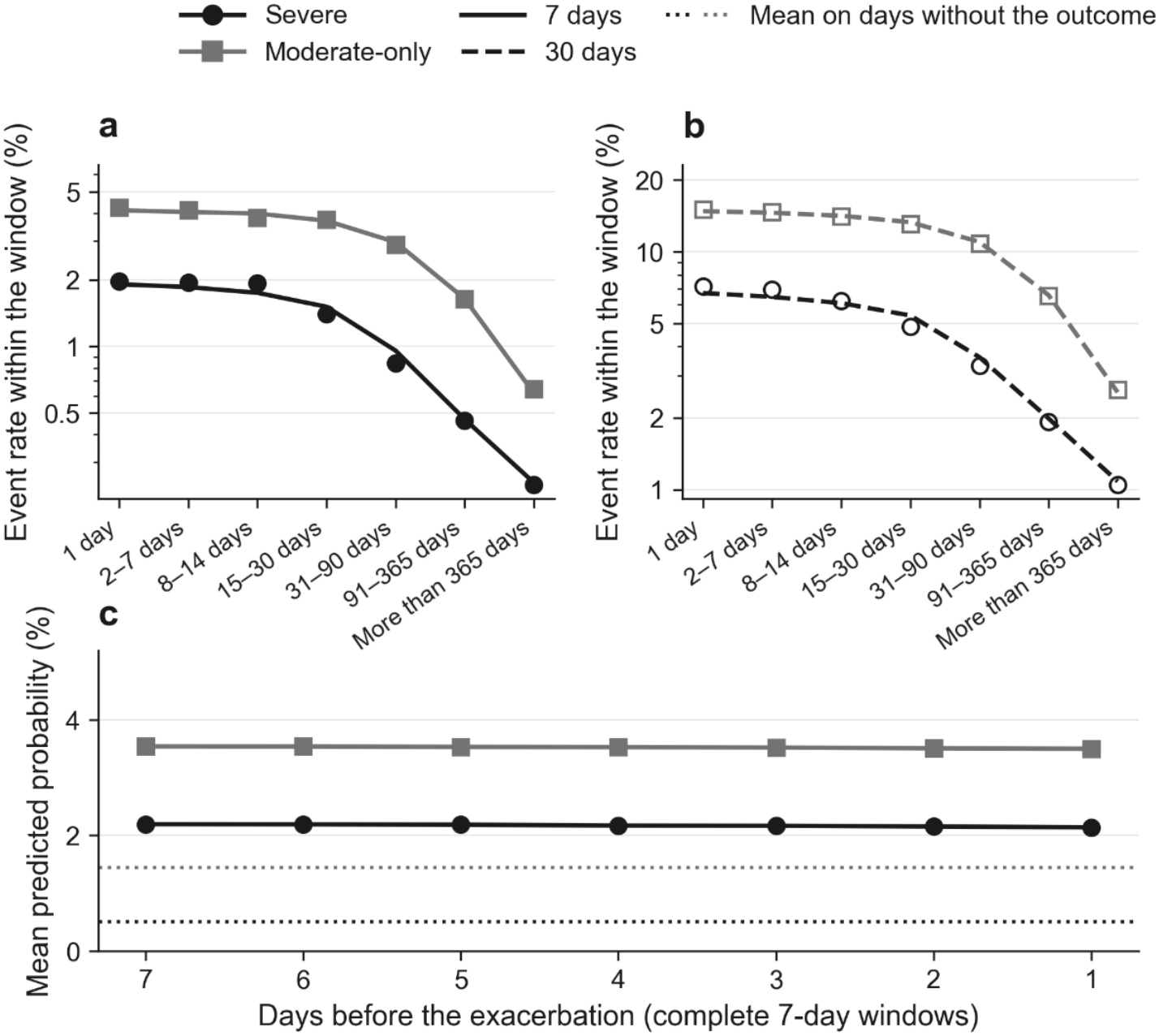
Temporal dynamics of AECOPD risk before and after exacerbations. a, b, Observed event rates (points) and mean predicted risks (lines) according to time since the last AECOPD episode ended, for the 7-day (a) and 30-day (b) prediction horizons (logarithmic y-axis). c, Mean predicted risks during the seven days preceding an AECOPD event, based on complete 7-day event windows. Dotted lines indicate mean predicted risks on outcome-negative patient-days. AECOPD, acute exacerbation of chronic obstructive pulmonary disease

In contrast, mean predicted risks did not increase as an AECOPD event approached. Across complete 7-day event windows, the mean predicted risk of a severe AECOPD was 2.19% seven days before the event and 2.14% one day before, compared with a mean predicted risk of 0.50% on outcome-negative patient-days; for moderate-only AECOPD the corresponding probabilities were 3.54% and 3.50%, compared with 1.45% (Fig. 5c). Illustrative individual risk trajectories showed a similar pattern, with an increase in predicted risk following an AECOPD episode, a gradual decline over time and no clear increase immediately preceding the subsequent AECOPD event (Supplementary Fig. 8).

### Monthly risk stratification

The test dataset comprised 153,656 scored patient-months; 8,553 months were excluded because their first day did not meet the landmark eligibility criteria. The observed 30-day risk of any AECOPD was 7.9%, closely matching the mean predicted risk (ratio: 1.00).

Across the four risk categories, observed 30-day risks of any AECOPD were 3.5%, 7.8%, 14.9% and 32.9%, respectively, with a rate ratio of 9.3 (95% CI 8.6-10.1) between the very high- and low-risk categories. The high-and very high-risk categories comprised approximately 20% of patient-months but captured 47.5% of outcome-positive patient-months, compared with 22.7% in the low-risk category. Corresponding rate ratios between the very high- and low-risk categories were 13.6 (95% CI 11.9-15.5) for severe AECOPD and 11.0 (95% CI 9.9-12.1) for moderate-only AECOPD (Table 4; Fig. 6a, b).

**Figure 6.**
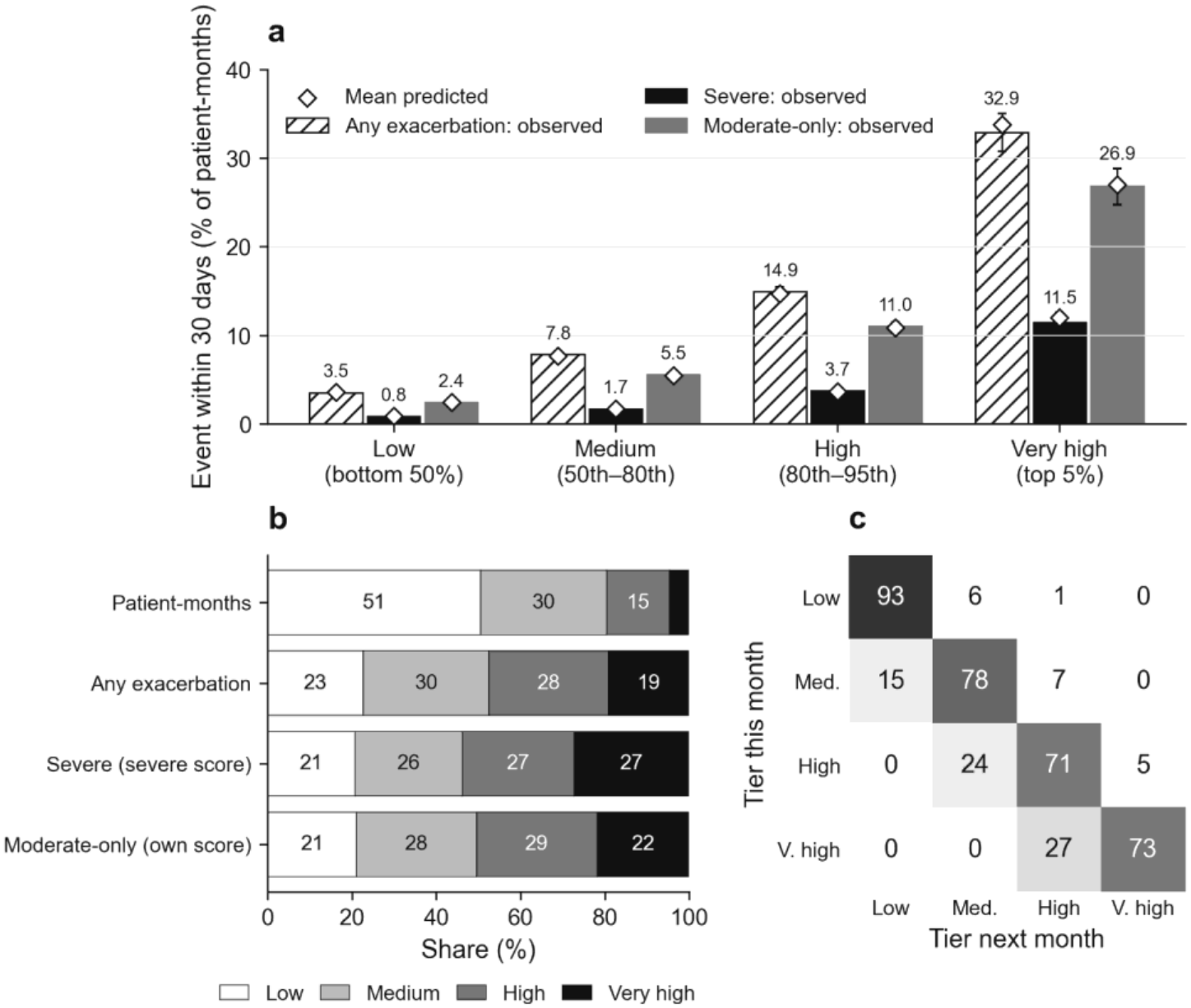
Monthly risk stratification for AECOPD in the test dataset. a, Observed 30-day risks (bars with 95% CIs) and mean predicted risks (diamonds) across the four risk categories for any, severe and moderate-only AECOPD. b, Distribution of patient-months and outcome-positive patient-months across risk categories. c, Transitions between risk categories for any AECOPD in consecutive calendar months, expressed as row percentages. Risk category thresholds were defined separately for each outcome using the 50th, 80th and 95th percentiles of predicted risk in the calibration dataset. AECOPD, acute exacerbation of chronic obstructive pulmonary disease; CI, confidence interval

**Table 4.**
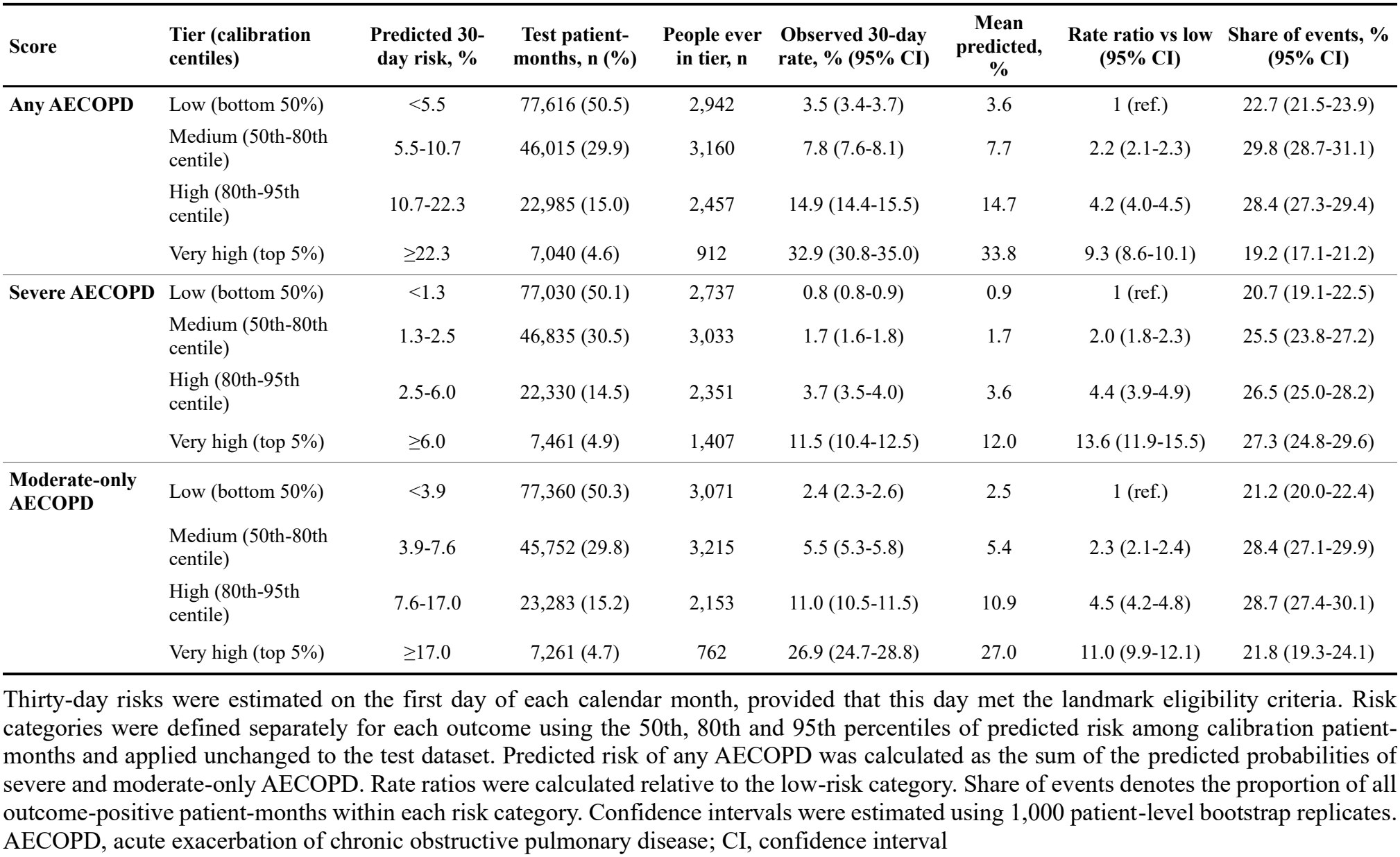
Monthly risk stratification for AECOPD in the test dataset.

Among patients with risk estimates in consecutive calendar months, 93.4% of low-risk and 73.1% of very high-risk patient-months for any AECOPD remained in the same category, with transitions across more than one category being uncommon (Fig. 6c).

## Discussion

This study developed and internally validated four ML-based dynamic risk prediction models for severe and moderate-only AECOPD over 7- and 30-day prediction horizons using routinely collected nationwide health insurance claims data linked to meteorological and air quality data. The models demonstrated moderate discrimination (AUROCs of 0.74-0.76) and good overall calibration. Exacerbation history, disease course and predictors reflecting disease severity and healthcare utilisation were the main contributors to model predictions, whereas medication adherence and environmental factors made relatively small contributions. Monthly risk stratification identified patient groups with substantially different exacerbation risks. However, the relatively low absolute precision reflects the difficulty of predicting rare events at the patient-day level, and mean predicted risks did not increase appreciably during the seven days preceding an exacerbation. Taken together, these findings suggest that the models may be more suitable for risk-based patient prioritisation than for early warning of impending exacerbations.

Previous studies have demonstrated the potential of routinely collected healthcare data to predict AECOPD^12^,^13^,^27^, although existing models have frequently focused on longer prediction horizons^9–11^. The recent international validation and recalibration of the Acute COPD Exacerbation Prediction Tool (ACCEPT 3.0) highlighted the importance of accounting for differences in exacerbation risk across healthcare settings^37^. Our study complements these approaches by incorporating time-varying predictors into daily updated estimates of short-term exacerbation risk. The substantial contribution of exacerbation history and disease course is consistent with the frequent-exacerbator phenotype described in the ECLIPSE study and with previous evidence on the temporal dynamics of exacerbation risk^4^,^16^,^17^. Predictors reflecting disease severity and treatment intensity, including home oxygen therapy, rescue medication supply and previous hospital admissions, also made substantial contributions, particularly to the severe AECOPD models^12^,^13^,^21^.

The relatively small contribution of medication adherence-related predictors should not be interpreted as evidence that adherence is clinically unimportant, given its established association with AECOPD risk^18^,^19^. Dispensing-based PDC estimates reflect medication availability rather than actual use and do not capture inhaler technique^31^. The slightly higher PDC values observed on patient-days preceding an exacerbation may reflect differences in underlying disease severity and treatment intensity. Another possible explanation is symptom-driven adherence, whereby patients may be less adherent to maintenance therapy during periods of clinical stability but resume more regular medication use and refilling in response to worsening symptoms, when the clinical deterioration preceding an exacerbation may already be underway^38^. The substantial contribution of rescue medication supply to model predictions is consistent with the possibility that changes in medication-related behaviour may reflect worsening clinical status^21^,^39^. More granular and direct measures of medication adherence and inhaler technique, for example through the use of digital inhalers with integrated sensors^40^,^41^, combined with more detailed information on prescribed treatment regimens and patients’ clinical status, may provide additional prognostic information.

Similarly, despite established associations between seasonal and environmental factors and AECOPD^20^,^22^, meteorological conditions and air quality made relatively small contributions to model predictions, particularly over the 30-day prediction horizon. This may partly reflect the limited ability of county-level environmental data to capture individual exposure and the short-term association between air pollution exposure and exacerbation risk^22^. Furthermore, some of the prognostic information provided by meteorological variables may already have been captured by seasonality predictors.

An important finding of this study is the distinction between dynamic risk prediction for patient prioritisation and early warning of impending exacerbations. Although predicted risks were elevated before an AECOPD event, no clear increase in mean predicted risk was observed during the seven days preceding the event. This may reflect the nature of claims data, which capture healthcare encounters and medication dispensings rather than changes in patients’ symptoms or physiological status. Previous research suggests that monitoring symptoms and physiological parameters may help distinguish impending exacerbations from day-to-day fluctuations in COPD^15^,^42^. Our findings highlight that regularly updated risk estimates do not necessarily provide early warning and that conventional measures of predictive performance may not adequately characterise a model’s suitability for this application. Assessing temporal changes in predicted risk before an event may therefore provide complementary information when evaluating models intended for early warning.

The monthly risk stratification analysis illustrates the potential of dynamic risk prediction to support proactive patient management in primary care. The high- and very high-risk categories for any AECOPD comprised approximately 20% of patient-months but accounted for 47.5% of all outcome-positive patient-months. Regularly updated risk categories could help primary care teams prioritise patients for proactive consultations to assess symptom control, medication adherence and inhaler technique, review exacerbation action plans, and consider pulmonary rehabilitation or specialist referral where appropriate^1^. The temporal stability of risk classification may facilitate integration into routine primary care workflows, although repeated identification of the same high-risk patients warrants consideration. Importantly, the low-risk category still accounted for 22.7% of all outcome-positive patient-months, indicating that model-guided prioritisation should complement rather than replace routine COPD management. Appropriate risk category thresholds should ultimately be determined in relation to available resources, intervention characteristics and the expected benefits of proactive patient management^34^.

The main strengths of this study include the use of nationwide longitudinal claims data comprising approximately 18.6 million eligible patient-days, the daily landmarking approach and patient-level allocation to separate training, calibration and test datasets. The comprehensive evaluation of predictive performance, predictor contributions, temporal risk dynamics and monthly risk stratification provided complementary insights into model behaviour and potential clinical applicability. Nevertheless, several limitations should be acknowledged. Data from the 2022–2024 period had been examined during earlier model development, and neither temporal nor external validation was performed. AECOPD events identified using claims-based definitions were not clinically adjudicated, and outcome misclassification may have occurred, particularly for moderate exacerbations, as antibiotic or systemic corticosteroid dispensings associated with respiratory diagnoses may reflect conditions other than AECOPD. Exacerbations that did not result in healthcare encounters or medication dispensings may also have been missed. The absence of clinical information, including spirometry, symptoms and smoking status, limited predictor availability. Dispensing-based adherence estimates may have been affected by the assumption of an unchanged expected treatment regimen and the exclusion of medication supply from before the assessment period. Claims reporting delays and the availability of PM2.5 forecasts at the time of prediction require further investigation. SHAP analysis was based on 2,000 test patient-days per model, and its results may be influenced by correlations between predictors. Furthermore, patient-day-level performance measures give greater weight to patients with longer follow-up. Finally, the eligibility criteria resulted in a study population at elevated risk of exacerbations, which may limit the generalisability of our findings to the broader COPD population, particularly patients with newly diagnosed COPD or no history of recorded exacerbations.

Future research should focus on temporal and external validation under realistic conditions of data availability^43^,^44^. Comparisons with simpler risk prediction approaches, including those based on exacerbation history alone, would help establish the added value of ML-based dynamic risk prediction. Further studies should investigate whether incorporating patient-reported symptoms, physiological measurements and more direct measures of medication adherence improve predictive performance and enable early warning. Prospective implementation studies are needed to determine whether model-guided patient prioritisation improves clinical outcomes and healthcare resource allocation in primary care.

## Conclusions

Dynamic risk prediction using routinely collected health insurance claims data is feasible, constitutes basis for automated alerting system, and may support proactive patient prioritisation in primary care by identifying patients at elevated short-term risk of AECOPD. However, additional data reflecting patients’ current clinical status may be needed to enable early warning of impending exacerbations. Temporal and external validation, together with prospective evaluation of clinical utility under realistic conditions of data availability, is warranted before clinical implementation.

## Acknowledgements

This research is part of the COPD-ALERT project. The “COPD-ALERT - Prediction of COPD exacerbations through artificial intelligence based monitoring of medication adherence and other medical data” project is granted by the 2024-1.2.3-HU-RIZONT International Excellence Program (National Research, Development and Innovation Office – NKFIH) [2024-1.2.3-HU-RIZONT-2024-00018]. This work was also supported by the János Bolyai Research Scholarship of the Hungarian Academy of Sciences [BO/00199/26/5]. The funders had no role in the study design, data analysis, interpretation of the results, preparation of the manuscript or decision to submit the manuscript for publication.

## Data availability

The individual-level claims data are held by the National Health Insurance Fund of Hungary and cannot be shared because of data protection restrictions. Aggregated results are available from the corresponding author on reasonable request, subject to the data holder’s approval.

## Code availability

The analysis code is available from the corresponding author upon reasonable request.

## Author contributions

All authors conceptualised and designed the study. AI and TA developed the methodology, performed the data analysis, and developed and validated the prediction models. AKG and MC contributed to data acquisition. JGP, JT, AN, SK, JFMvB, PK, IM, AKG and MC contributed to the methodological development and interpretation of the results. TA supervised the study. AI and TA drafted the manuscript. All authors critically revised the manuscript for important intellectual content and read and approved the final version.

