## Supplementary Information for "Dynamic risk prediction of moderate and severe COPD exacerbations in primary care using routinely collected claims data: development and internal validation of machine learning models"


Reference numbers in this file refer to the reference list of the main article.

---

**Supplementary Table 1. TRIPOD+AI reporting checklist.**

| Section/topic | Item | D/E | Checklist item | Reported in |
| --- | --- | --- | --- | --- |
| **Title** | 1 | D;E | Identify the study as developing or evaluating the performance of a multivariable prediction model, the target population, and the outcome to be predicted | Title |
| **Abstract** | 2 | D;E | See TRIPOD+AI for Abstracts checklist | Abstract |
| **Background** | 3a | D;E | Explain the healthcare context (including whether diagnostic or prognostic) and rationale for developing or evaluating the prediction model, including references to existing models | Introduction |
| | 3b | D;E | Describe the target population and the intended purpose of the prediction model in the context of the care pathway, including its intended users (e.g., healthcare professionals, patients, public) | Introduction; Discussion |
| | 3c | D;E | Describe any known health inequalities between sociodemographic groups | Not reported |
| **Objectives** | 4 | D;E | Specify the study objectives, including whether the study describes the development or validation of a prediction model (or both) | Introduction |
| **Data** | 5a | D;E | Describe the sources of data separately for the development and evaluation datasets (e.g., randomised trial, cohort, routine care or registry data), the rationale for using these data, and representativeness of the data | Methods; Discussion |
| | 5b | D;E | Specify the dates of the collected participant data, including start and end of participant accrual; and, if applicable, end of follow-up | Methods |
| **Participants** | 6a | D;E | Specify key elements of the study setting (e.g., primary care, secondary care, general population) including the number and location of centres | Methods |
| | 6b | D;E | Describe the eligibility criteria for study participants | Methods |
| | 6c | D;E | Give details of any treatments received, and how they were handled during model development or evaluation, if relevant | Methods |
| **Data preparation** | 7 | D;E | Describe any data pre-processing and quality checking, including whether this was similar across relevant sociodemographic groups | Methods |
| **Outcome** | 8a | D;E | Clearly define the outcome that is being predicted and the time horizon, including how and when assessed, the rationale for choosing this outcome, and whether the method of outcome assessment is consistent across sociodemographic groups | Methods |
| | 8b | D;E | If outcome assessment requires subjective interpretation, describe the qualifications and demographic characteristics of the outcome assessors | Not applicable |
| | 8c | D;E | Report any actions to blind assessment of the outcome to be predicted | Not applicable |
| **Predictors** | 9a | D | Describe the choice of initial predictors (e.g., literature, previous models, all available predictors) and any pre-selection of predictors before model building | Methods |
| | 9b | D;E | Clearly define all predictors, including how and when they were measured (and any actions to blind assessment of predictors for the outcome and other predictors) | Methods |
| | 9c | D;E | If predictor measurement requires subjective interpretation, describe the qualifications and demographic characteristics of the predictor assessors | Not applicable |
| **Sample size** | 10 | D;E | Explain how the study size was arrived at (separately for development and evaluation), and justify that the study size was sufficient to answer the research question. Include details of any sample size calculation | Methods; Results |
| **Missing data** | 11 | D;E | Describe how missing data were handled. Provide reasons for omitting any data | Methods |
| **Analytical methods** | 12a | D | Describe how the data were used (e.g., for development and evaluation of model performance) in the analysis, including whether the data were partitioned, considering any sample size requirements | Methods |
| | 12b | D | Depending on the type of model, describe how predictors were handled in the analyses (functional form, rescaling, transformation, or any standardisation) | Methods |
| | 12c | D | Specify the type of model, rationale, all model-building steps, including any hyperparameter tuning, and method for internal validation | Methods |
| | 12d | D;E | Describe if and how any heterogeneity in estimates of model parameter values and model performance was handled and quantified across clusters (e.g., hospitals, countries) | Not applicable |
| | 12e | D;E | Specify all measures and plots used (and their rationale) to evaluate model performance (e.g., discrimination, calibration, clinical utility) and, if relevant, to compare multiple models | Methods |

| Section/topic | Item | D/E | Checklist item | Reported in |
| --- | --- | --- | --- | --- |
| | 12f | E | Describe any model updating (e.g., recalibration) arising from the model evaluation, either overall or for particular sociodemographic groups or settings | Methods |
| | 12g | E | For model evaluation, describe how the model predictions were calculated (e.g., formula, code, object, application programming interface) | Methods |
| **Class imbalance** | 13 | D;E | If class imbalance methods were used, state why and how this was done, and any subsequent methods to recalibrate the model or the model predictions | Not applicable |
| **Fairness** | 14 | D;E | Describe any approaches that were used to address model fairness and their rationale | Not reported |
| **Model output** | 15 | D | Specify the output of the prediction model (e.g., probabilities, classification). Provide details and rationale for any classification and how the thresholds were identified | Methods |
| **Training versus evaluation** | 16 | D;E | Identify any differences between the development and evaluation data in healthcare setting, eligibility criteria, outcome, and predictors | Methods; Results |
| **Ethical approval** | 17 | D;E | Name the institutional research board or ethics committee that approved the study and describe the participant-informed consent or the ethics committee waiver of informed consent | Methods; Declarations |
| **Funding** | 18a | D;E | Give the source of funding and the role of the funders for the present study | Declarations |
| **Conflicts of interest** | 18b | D;E | Declare any conflicts of interest and financial disclosures for all authors | Declarations |
| **Protocol** | 18c | D;E | Indicate where the study protocol can be accessed or state that a protocol was not prepared | Not reported |
| **Registration** | 18d | D;E | Provide registration information for the study, including register name and registration number, or state that the study was not registered | Not reported |
| **Data sharing** | 18e | D;E | Provide details of the availability of the study data | Data availability |
| **Code sharing** | 18f | D;E | Provide details of the availability of the analytical code | Code availability |
| **Patient and public involvement** | 19 | D;E | Provide details of any patient and public involvement during the design, conduct, reporting, interpretation, or dissemination of the study or state no involvement | Not reported |
| **Participants** | 20a | D;E | Describe the flow of participants through the study, including the number of participants with and without the outcome and, if applicable, a summary of the follow-up time. A diagram may be helpful | Methods; Results |
| | 20b | D;E | Report the characteristics overall and, where applicable, for each data source or setting, including the key dates, key predictors (including demographics), treatments received, sample size, number of outcome events, follow-up time, and amount of missing data. A table may be helpful. Report any differences across key demographic groups | Results |
| | 20c | E | For model evaluation, show a comparison with the development data of the distribution of important predictors (demographics, predictors, and outcome) | Results |
| **Model development** | 21 | D;E | Specify the number of participants and outcome events in each analysis (e.g., for model development, hyperparameter tuning, model evaluation) | Methods; Results |
| **Model specification** | 22 | D | Provide details of the full prediction model (e.g., formula, code, object, application programming interface) to allow predictions in new individuals and to enable third-party evaluation and implementation, including any restrictions to access or re-use (e.g., freely available, proprietary) | Methods; Code availability |
| **Model performance** | 23a | D;E | Report model performance estimates with confidence intervals, including for any key subgroups (e.g., sociodemographic). Consider plots to aid presentation | Results |
| | 23b | D;E | If examined, report results of any heterogeneity in model performance across clusters | Not applicable |
| **Model updating** | 24 | E | Report the results from any model updating, including the updated model and subsequent performance | Results |
| **Interpretation** | 25 | D;E | Give an overall interpretation of the main results, including issues of fairness in the context of the objectives and previous studies | Discussion |
| **Limitations** | 26 | D;E | Discuss any limitations of the study (such as a non-representative sample, sample size, overfitting, missing data) and their effects on any biases, statistical uncertainty, and generalizability | Discussion |
| **Usability of the model in the context of current care** | 27a | D | Describe how poor quality or unavailable input data (e.g., predictor values) should be assessed and handled when implementing the prediction model | Methods; Discussion |
| | 27b | D | Specify whether users will be required to interact in the handling of the input data or use of the model, and what level of expertise is required of users | Discussion |
| | 27c | D;E | Discuss any next steps for future research, with a specific view to applicability and generalizability of the model | Discussion; Conclusions |

Checklist items follow TRIPOD+AI (version of 11 January 2024)[36]. D, items relevant only to model development; E, items relating solely to model evaluation; D;E, items applicable to both. The last column gives the section of this manuscript in which each item is reported.

**Supplementary Table 2. Medication groups and ATC codes used for predictor and outcome definitions.**

| Medicine group | ATC codes | Note |
| --- | --- | --- |
| SABA, rescue | R03AC02 | Salbutamol |
| SAMA, rescue | R03BB01 | Ipratropium |
| SABA plus SAMA combination, rescue | R03AL01 | Fixed-dose combination |
| LABA | R03AC12, R03AC13, R03AC18, R03AC19 | Four single-ingredient products |
| LAMA | R03BB04, R03BB05, R03BB06, R03BB07 | Four single-ingredient products |
| ICS | R03BA02, R03BA05, R03BA08 | Three single-ingredient products |
| LABA plus ICS combination | R03AK06, R03AK07, R03AK08, R03AK10, R03AK12, R03AK13, R03AK14 | Counts towards both LABA and ICS |
| LABA plus LAMA combination | R03AL03, R03AL04, R03AL05, R03AL06 | Counts towards both LABA and LAMA |
| LABA plus LAMA plus ICS combination | R03AL08, R03AL09, R03AL11, R03AL12 | Counts towards LABA, LAMA and ICS |
| Methylxanthine (theophylline, aminophylline) | R03DA04, R03DA05 | Used as a yes/no flag only |
| Home oxygen therapy | V03AN01 | Used as a yes/no flag only |
| Systemic corticosteroid (outcome) | H02AB | Defines a moderate event with a respiratory diagnosis |
| Respiratory antibiotics (outcome) | J01AA, J01CA, J01CR, J01DC, J01FA, J01MA | Tetracyclines, broad-spectrum penicillins, penicillin plus beta-lactamase inhibitor, second-generation cephalosporins, macrolides, fluoroquinolones. Defines a moderate event with a respiratory diagnosis |

Fixed-dose combination inhalers contributed to the medication supply of each constituent therapeutic component. Systemic corticosteroids and antibiotics were used to identify moderate AECOPD when dispensed on prescriptions carrying a respiratory diagnosis. AECOPD, acute exacerbation of chronic obstructive pulmonary disease; ATC, Anatomical Therapeutic Chemical classification; ICS, inhaled corticosteroid; LABA, long-acting $beta_2$-agonist; LAMA, long-acting muscarinic antagonist; SABA, short-acting $beta_2$-agonist; SAMA, short-acting muscarinic antagonist

**Supplementary Table 3. Definitions, units of measurement, and calculation rules for the 66 predictors included in the prediction models.**

| Group | Predictor | Unit | Definition |
| --- | --- | --- | --- |
| **Demographics and seasonality** | Age (years) | years | Completed years of age on landmark date D. |
| **Demographics and seasonality** | Sex (1 = male code, 0 = female code) | 0/1 | Male = 1 (source code 1); female = 0 (source code 2). |
| **Demographics and seasonality** | Season, sine of day of year | −1 to 1 | Sine transformation of the calendar month of D on a 12-month cycle. |
| **Demographics and seasonality** | Season, cosine of day of year | −1 to 1 | Cosine transformation of the calendar month of D on a 12-month cycle. Together with the sine transformation, this provides a continuous representation of seasonality. |
| **Disease course** | Days since COPD confirmation | days | Number of days between the date of COPD confirmation and D (at least 365 days for all eligible patient-days). |
| **Disease course** | Days since the last exacerbation episode ended | days | Number of days between the end date of the most recent AECOPD episode and D. The first eligible day immediately following an episode has a value of 1. |
| **Exacerbation history** | Severe episodes ended 1-30 days before D | count | Number of severe AECOPD episodes ending 1-30 days before D. |
| **Exacerbation history** | Severe episodes ended 31-90 days before D | count | Number of severe AECOPD episodes ending 31-90 days before D. |
| **Exacerbation history** | Severe episodes ended 91-365 days before D | count | Number of severe AECOPD episodes ending 91-365 days before D. |
| **Exacerbation history** | Moderate episodes ended 1-30 days before D | count | Number of moderate AECOPD episodes ending 1-30 days before D. |
| **Exacerbation history** | Moderate episodes ended 31-90 days before D | count | Number of moderate AECOPD episodes ending 31-90 days before D. |
| **Exacerbation history** | Moderate episodes ended 91-365 days before D | count | Number of moderate AECOPD episodes ending 91-365 days before D. |
| **Healthcare utilisation** | COPD outpatient days, 30 days before D | days | Number of distinct days with an outpatient encounter with a primary diagnosis of COPD 1-30 days before D. Encounters occurring during an acute hospital admission were excluded. |
| **Healthcare utilisation** | COPD outpatient days, 31-90 days before D | days | Number of distinct days with an outpatient encounter with a primary diagnosis of COPD 31-90 days before D. Encounters occurring during an acute hospital admission were excluded. |
| **Healthcare utilisation** | COPD outpatient encounters, past year | encounters | Number of outpatient encounters with a primary diagnosis of COPD during the 365 days preceding D. Encounters with multiple billing records were counted once. |
| **Healthcare utilisation** | Other outpatient encounters, past year | encounters | Number of outpatient encounters with a primary diagnosis other than COPD during the 365 days preceding D. |

| Group | Predictor | Unit | Definition |
| --- | --- | --- | --- |
| **Healthcare utilisation** | COPD admissions, past year | admissions | Number of acute hospital admissions with a primary diagnosis of COPD during the 365 days preceding D, based on admission dates. |
| **Healthcare utilisation** | Other acute admissions, past year | admissions | Number of acute hospital admissions with a primary diagnosis other than COPD during the 365 days preceding D, based on admission dates. |
| **Healthcare utilisation** | Chronic-care admissions, past year | admissions | Number of chronic-care hospital admissions during the 365 days preceding D, irrespective of diagnosis. |
| **Recent medication dispensings** | Rescue-inhaler dispensing days, 30 days before D | days | Number of distinct days with at least one dispensing of SABA, SAMA or their fixed-dose combination 1-30 days before D. |
| **Recent medication dispensings** | Rescue-inhaler dispensing days, 31-90 days before D | days | Number of distinct days with at least one dispensing of SABA, SAMA or their fixed-dose combination 31-90 days before D. |
| **Recent medication dispensings** | Maintenance-inhaler dispensing days, 30 days before D | days | Number of distinct days with at least one dispensing of an inhaled maintenance medication 1-30 days before D. Methylxanthines were excluded. |
| **Recent medication dispensings** | Maintenance-inhaler dispensing days, 31-90 days before D | days | Number of distinct days with at least one dispensing of an inhaled maintenance medication 31-90 days before D. Methylxanthines were excluded. |
| **Comorbidities and home oxygen therapy** | Charlson comorbidity index (without lung disease) | points | Charlson comorbidity index calculated using the Quan ICD-10 coding algorithm, based on diagnoses recorded during the 730 days preceding D. The chronic lung disease item and age were excluded from the score. |
| **Comorbidities and home oxygen therapy** | Chronic lung disease recorded in the Charlson index | 0/1 | Indicator of a chronic lung disease diagnosis meeting the corresponding Quan–Charlson definition during the 730 days preceding D. |
| **Comorbidities and home oxygen therapy** | Home oxygen in the past year | 0/1 | At least one dispensing of medical oxygen (ATC V03AN01) during the 12 months preceding D. |
| **Maintenance treatment regimen and rescue medication supply** | ICS expected, last quarter | 0/1 | ICS was included in the expected treatment regimen for the most recent quarter, as defined in Note a. |
| **Maintenance treatment regimen and rescue medication supply** | LABA expected, last quarter | 0/1 | LABA was included in the expected treatment regimen for the most recent quarter, as defined in Note a. |
| **Maintenance treatment regimen and rescue medication supply** | LAMA expected, last quarter | 0/1 | LAMA was included in the expected treatment regimen for the most recent quarter, as defined in Note a. |
| **Maintenance treatment regimen and rescue medication supply** | Short-acting beta-agonist supply, last quarter (days) | days | Total days of SABA therapy supplied through dispensings during the 90 days preceding D, divided by 90. |
| **Maintenance treatment regimen and rescue medication supply** | Short-acting antimuscarinic supply, last quarter (days) | days | Total days of SAMA therapy supplied through dispensings during the 90 days preceding D, divided by 90. |
| **Maintenance treatment regimen and rescue medication supply** | Methylxanthine dispensed in the past year | 0/1 | At least one dispensing of theophylline or aminophylline during the 12 months preceding D. |
| **Medication adherence** | Overall PDC, 0-3 months | 0-1 or empty | Overall inhaled maintenance therapy PDC during months 0-3 preceding D (Notes a-c). |
| **Medication adherence** | Overall PDC, 3-6 months | 0-1 or empty | Overall inhaled maintenance therapy PDC during months 3-6 preceding D (Notes a-c). |
| **Medication adherence** | Overall PDC, 6-9 months | 0-1 or empty | Overall inhaled maintenance therapy PDC during months 6-9 preceding D (Notes a-c). |
| **Medication adherence** | Overall PDC, 9-12 months | 0-1 or empty | Overall inhaled maintenance therapy PDC during months 9-12 preceding D (Notes a-c). |
| **Medication adherence** | Overall PDC, 12 months | 0-1 or empty | Overall inhaled maintenance therapy PDC during the entire 12-month assessment period preceding D (Notes a-c). |
| **Medication adherence** | Change in overall PDC, most recent quarter | −1 to 1 or empty | Overall PDC during months 0-3 minus overall PDC during months 3-6 preceding D (Note d). |
| **Medication adherence** | Change in overall PDC, second quarter | −1 to 1 or empty | Overall PDC during months 3-6 minus overall PDC during months 6-9 preceding D (Note d). |
| **Medication adherence** | Change in overall PDC, third quarter | −1 to 1 or empty | Overall PDC during months 6-9 minus overall PDC during months 9-12 preceding D (Note d). |
| **Medication adherence** | ICS PDC, 0-3 months | 0-1 or empty | Component-specific PDC for ICS during months 0-3 preceding D (Notes a-c). |
| **Medication adherence** | ICS PDC, 3-6 months | 0-1 or empty | Component-specific PDC for ICS during months 3-6 preceding D (Notes a-c). |
| **Medication adherence** | ICS PDC, 6-9 months | 0-1 or empty | Component-specific PDC for ICS during months 6-9 preceding D (Notes a-c). |
| **Medication adherence** | ICS PDC, 9-12 months | 0-1 or empty | Component-specific PDC for ICS during months 9-12 preceding D (Notes a-c). |
| **Medication adherence** | LABA PDC, 0-3 months | 0-1 or empty | Component-specific PDC for LABA during months 0-3 preceding D (Notes a-c). |
| **Medication adherence** | LABA PDC, 3-6 months | 0-1 or empty | Component-specific PDC for LABA during months 3-6 preceding D (Notes a-c). |
| **Medication adherence** | LABA PDC, 6-9 months | 0-1 or empty | Component-specific PDC for LABA during months 6-9 preceding D (Notes a-c). |

| Group | Predictor | Unit | Definition |
| --- | --- | --- | --- |
| **Medication adherence** | LABA PDC, 9-12 months | 0-1 or empty | Component-specific PDC for LABA during months 9-12 preceding D (Notes a-c). |
| **Medication adherence** | LAMA PDC, 0-3 months | 0-1 or empty | Component-specific PDC for LAMA during months 0-3 preceding D (Notes a-c). |
| **Medication adherence** | LAMA PDC, 3-6 months | 0-1 or empty | Component-specific PDC for LAMA during months 3-6 preceding D (Notes a-c). |
| **Medication adherence** | LAMA PDC, 6-9 months | 0-1 or empty | Component-specific PDC for LAMA during months 6-9 preceding D (Notes a-c). |
| **Medication adherence** | LAMA PDC, 9-12 months | 0-1 or empty | Component-specific PDC for LAMA during months 9-12 preceding D (Notes a-c). |
| **Meteorological conditions and air quality** | Mean temperature, 3 days before D (°C) | mean over window | County-level mean of daily temperature over the 3 days ending on D−1. |
| **Meteorological conditions and air quality** | Mean temperature, 7 days before D (°C) | mean over window | County-level mean of daily temperature over the 7 days ending on D−1. |
| **Meteorological conditions and air quality** | Mean temperature, 14 days before D (°C) | mean over window | County-level mean of daily temperature over the 14 days ending on D−1. |
| **Meteorological conditions and air quality** | Mean relative humidity, 3 days before D (%) | mean over window | County-level mean of daily relative humidity over the 3 days ending on D−1. |
| **Meteorological conditions and air quality** | Mean relative humidity, 7 days before D (%) | mean over window | County-level mean of daily relative humidity over the 7 days ending on D−1. |
| **Meteorological conditions and air quality** | Mean relative humidity, 14 days before D (%) | mean over window | County-level mean of daily relative humidity over the 14 days ending on D−1. |
| **Meteorological conditions and air quality** | Mean daily precipitation, 3 days before D (mm) | mean over window | County-level mean of daily precipitation over the 3 days ending on D−1. |
| **Meteorological conditions and air quality** | Mean daily precipitation, 7 days before D (mm) | mean over window | County-level mean of daily precipitation over the 7 days ending on D−1. |
| **Meteorological conditions and air quality** | Mean daily precipitation, 14 days before D (mm) | mean over window | County-level mean of daily precipitation over the 14 days ending on D−1. |
| **Meteorological conditions and air quality** | Mean wind speed at 10 m, 3 days before D (km/h) | mean over window | County-level mean of daily wind speed at 10 m above ground level over the 3 days ending on D−1. |
| **Meteorological conditions and air quality** | Mean wind speed at 10 m, 7 days before D (km/h) | mean over window | County-level mean of daily wind speed at 10 m above ground level over the 7 days ending on D−1. |
| **Meteorological conditions and air quality** | Mean wind speed at 10 m, 14 days before D (km/h) | mean over window | County-level mean of daily wind speed at 10 m above ground level over the 14 days ending on D−1. |
| **Meteorological conditions and air quality** | PM2.5 field for the day after D ($\mu g/m^3$) | $\mu g/m^3$ | County-level CAMS-derived PM2.5 concentration for the day following D (Note e). |
| **Meteorological conditions and air quality** | PM2.5 field for days 2-3 after D ($\mu g/m^3$) | $\mu g/m^3$ | County-level mean CAMS-derived PM2.5 concentration for the second and third days following D (Note e). |

AECOPD, acute exacerbation of chronic obstructive pulmonary disease; ATC, Anatomical Therapeutic Chemical classification; CAMS, Copernicus Atmosphere Monitoring Service; COPD, chronic obstructive pulmonary disease; D, landmark date; ICS, inhaled corticosteroid; ICD-10, International Classification of Diseases, 10th revision; LABA, long-acting $beta_2$-agonist; LAMA, long-acting muscarinic antagonist; PDC, proportion of days covered; PM2.5, fine particulate matter with an aerodynamic diameter of 2.5 µm or less; SABA, short-acting $beta_2$-agonist; SAMA, short-acting muscarinic antagonist.

a. Expected inhaled maintenance treatment regimen. For each landmark date (D), the expected treatment regimen was established based on medication dispensings during the 12-month period preceding the adherence assessment period (i.e. between D−24 months and D−12 months). An inhaled maintenance therapy component (ICS, LABA or LAMA) was considered part of the expected regimen if it had been dispensed at least once during this period. The expected regimen was assumed to remain unchanged throughout the subsequent 12-month adherence assessment period, allowing treatment discontinuation to be reflected in lower PDC values rather than the removal of the corresponding treatment component from the expected regimen.

b. Medication availability and stock management. Medication availability was determined from dispensings recorded during the 12 months preceding D, using the number of medication packages dispensed and the corresponding days of therapy per package. Stockpiling was permitted within the assessment period, but medication supply from dispensings before this period was not carried forward. Fixed-dose combination inhalers contributed to the medication supply of each of their constituent therapeutic components. Same-day dispensings were aggregated before rounding to whole days of therapy. When patients switched between medicinal products within the same therapeutic component, any remaining supply of the previous product was discarded.

c. Calculation of PDC. PDC was calculated as the number of covered days divided by the number of days for which treatment was expected, with values capped at 1[31]. For overall inhaled maintenance therapy PDC, a day was considered covered if at least one inhaled maintenance therapy component was available. Component-specific PDC was calculated separately for ICS, LABA and LAMA. When no inhaled maintenance therapy or specific therapeutic component was expected, the corresponding PDC value was treated as missing rather than zero. A PDC of zero indicated that treatment was expected but no expected treatment days were covered.

d. Temporal changes in medication adherence. Changes in overall PDC were calculated as the difference between PDC values in consecutive three-month periods, subtracting the earlier value from the more recent value. Positive values indicated increasing medication coverage and negative values indicated decreasing coverage. The corresponding change was treated as missing if either quarterly PDC value was missing.

e. Meteorological and air quality data. Meteorological predictors were derived from historical reanalysis data, with all look-back periods ending on D−1. PM2.5 predictors were derived from CAMS data corresponding to days following D. The issue time of the CAMS-derived PM2.5 fields was not audited; therefore, their availability at the landmark date could not be confirmed.

General calculation rules: All healthcare-related predictors were derived from records dated before D. Meteorological predictors were treated as missing when the corresponding time series was incomplete. Missing predictor values were not imputed.

**Supplementary Table 4. XGBoost model specification and hyperparameter settings.**

| Setting | Value |
| --- | --- |
| Model type | Gradient-boosted decision trees (XGBoost), logistic loss, one model per outcome |
| Tree depth | 3 levels |
| Learning rate | 0.05 |
| Number of trees | 120 |
| L2 penalty on leaf values | 10 |
| Row sampling per tree | None (all rows) |
| Minimum weight in a leaf | 255, set as 150 × (training days) / 6,581,955, rounded |
| Split search | Histogram method |
| Missing values | Left empty and routed by the trees along a learned default direction |
| Random seed | 20260921 |
| Predictors | 66, none removed |
| Training rows | All scored training days: 11,183,363 |

Settings were fixed before the final fit after a pre-specified comparison of six candidate settings on an earlier calendar slice; no candidate improved log loss by the required 1%.

**Supplementary Table 5. Identification of high-risk event windows for 7-day AECOPD outcomes.**

| Outcome | Event windows | Complete 7-day windows | ≥1 day in top 1% | ≥1 day in top 5% | ≥1 day in top 10% |
| --- | --- | --- | --- | --- | --- |
| Severe AECOPD, 7 days | 3,449 | 3,145 | 16.3% | 34.8% | 47.6% |
| Moderate-only AECOPD, 7 days | 10,122 | 9,496 | 10.0% | 25.8% | 38.1% |

An event window is a run of consecutive test days followed by the outcome within 7 days. AECOPD, acute exacerbation of chronic obstructive pulmonary disease

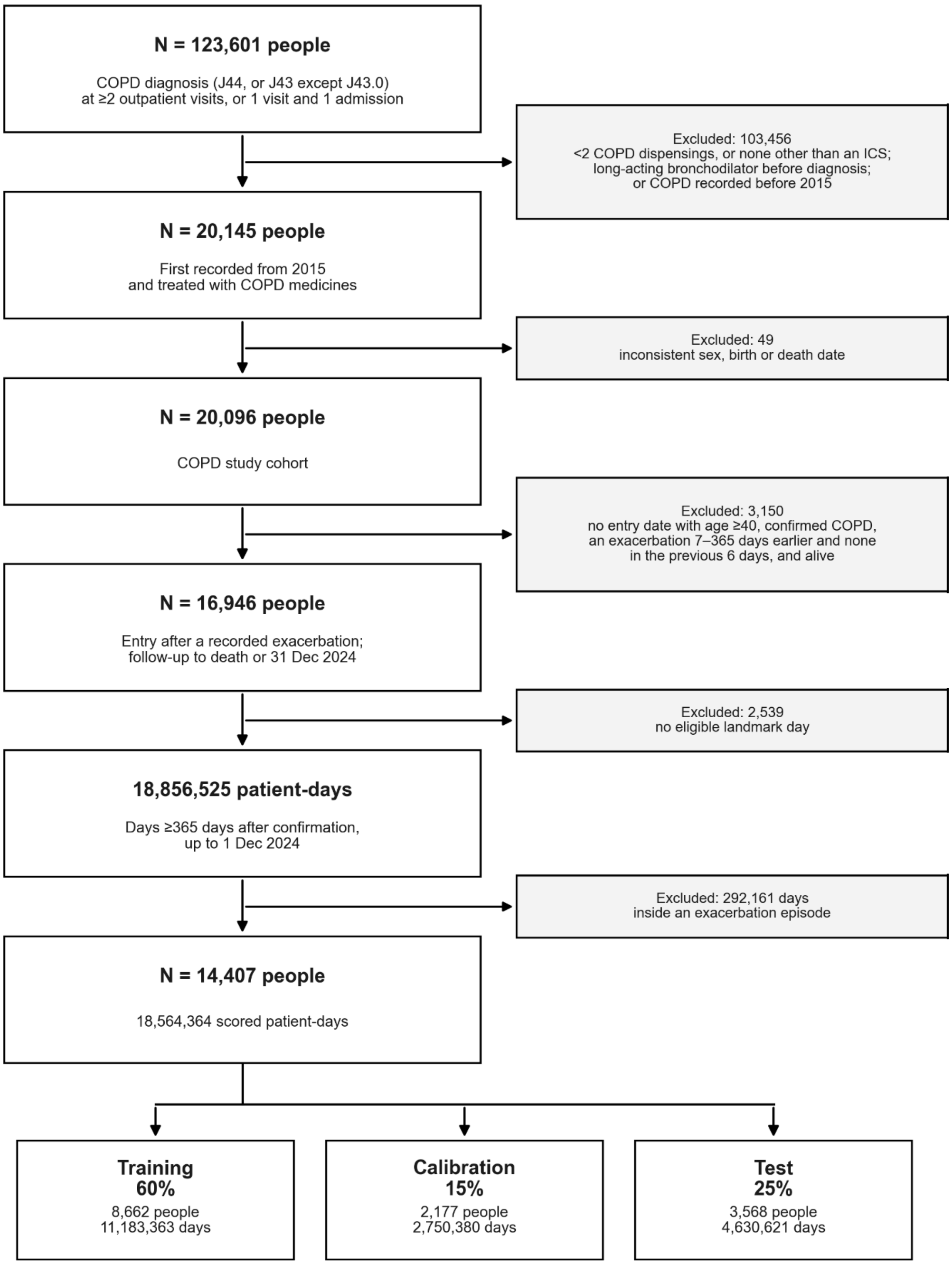


**Supplementary Figure 1. Selection of people and patient-days from the national claims database.** AECOPD, acute exacerbation of chronic obstructive pulmonary disease; COPD, chronic obstructive pulmonary disease; ICS, inhaled corticosteroid

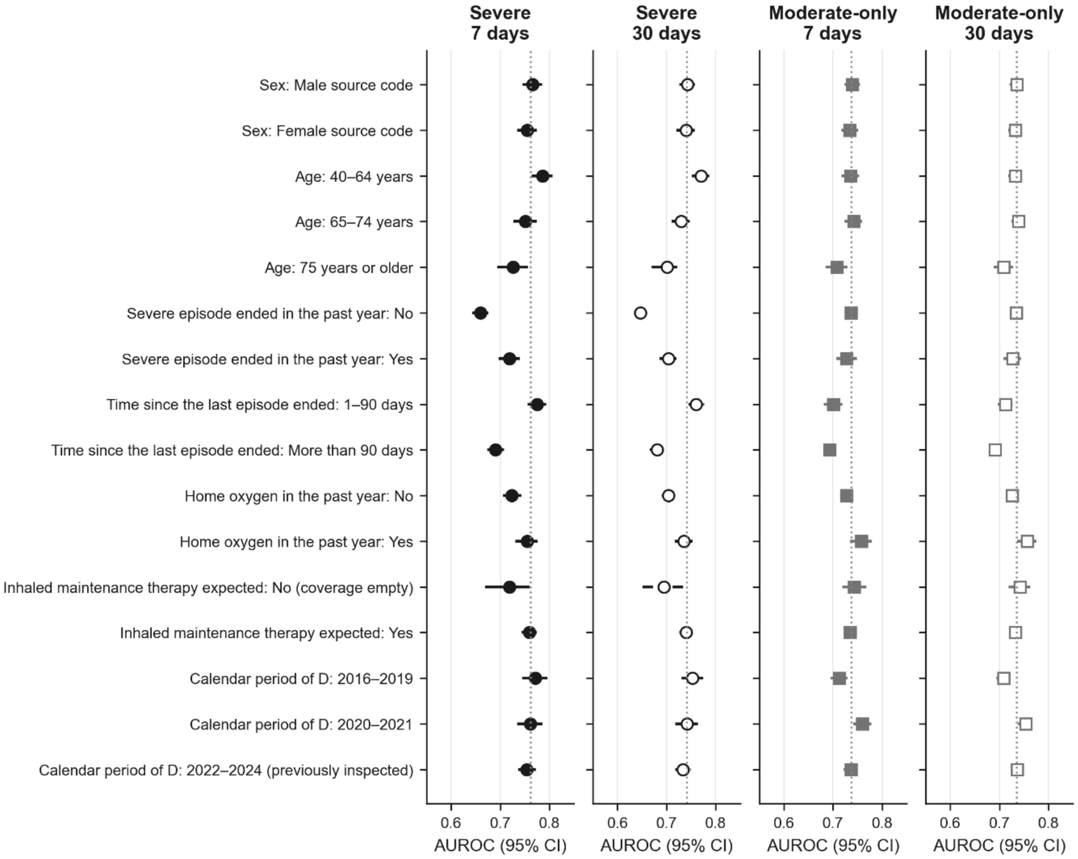


**Supplementary Figure 2. Model discrimination across subgroups of test patient-days.** Points and horizontal lines represent AUROCs and 95% CIs estimated using 1,000 patient-level bootstrap replicates. Dotted vertical lines indicate the overall AUROC for each model. Subgroups were defined at the landmark date. AECOPD, acute exacerbation of chronic obstructive pulmonary disease; AUROC, area under the receiver operating characteristic curve; CI, confidence interval

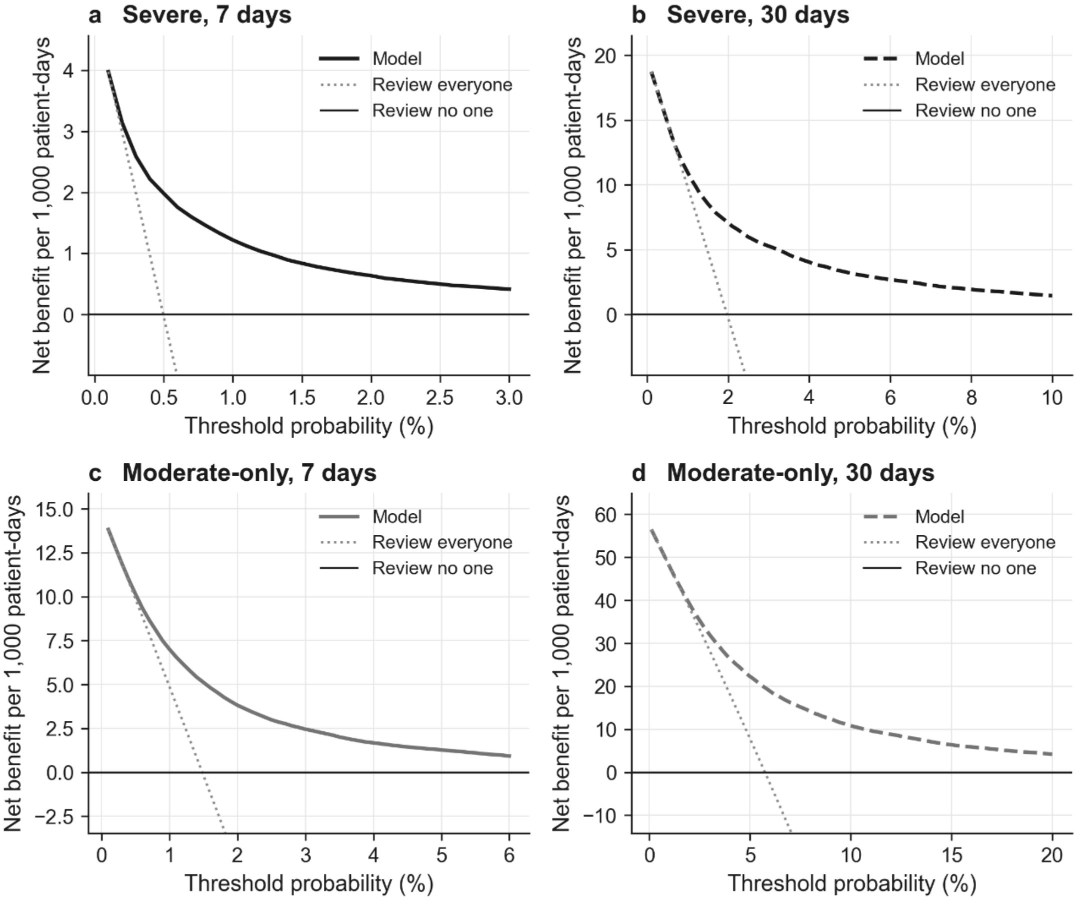


**Supplementary Figure 3. Exploratory decision curve analysis of the four AECOPD prediction models.** Net benefit per 1,000 test patient-days across risk thresholds for severe AECOPD within 7 days (a) and 30 days (b), and moderate-only AECOPD within 7 days (c) and 30 days (d). Model-guided patient-day selection was compared with strategies of reviewing all or no patient-days. No specific risk threshold is recommended. AECOPD, acute exacerbation of chronic obstructive pulmonary disease

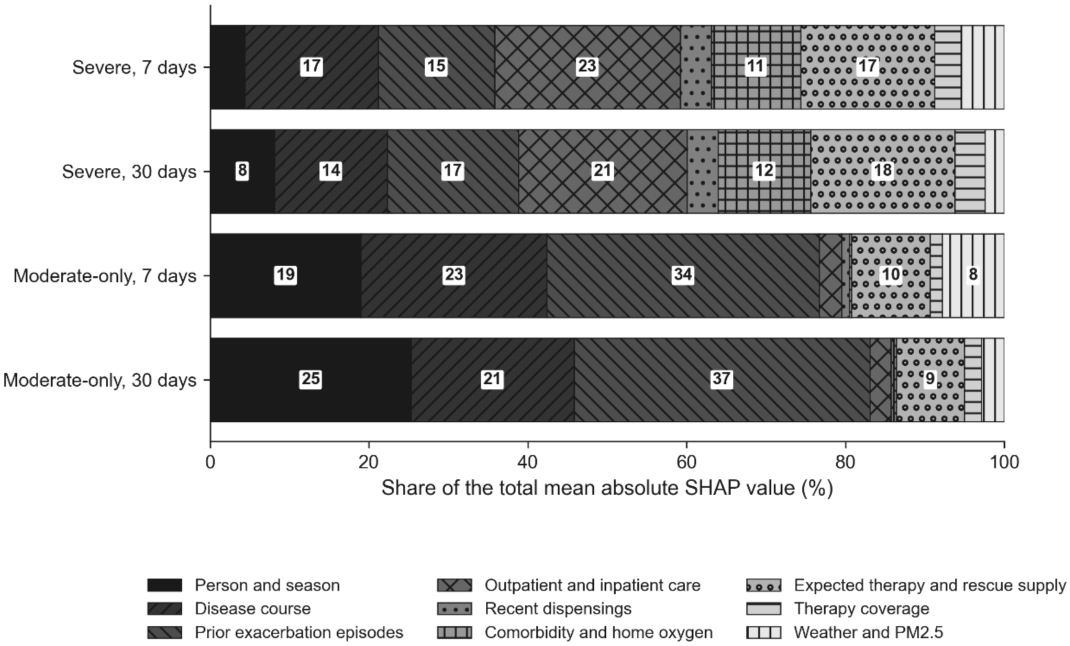


**Supplementary Figure 4. Relative contribution of predictor groups to model predictions.** Proportion of the total mean absolute SHAP values attributable to each of the nine predictor groups, based on 2,000 randomly sampled test patient-days per model. AECOPD, acute exacerbation of chronic obstructive pulmonary disease; SHAP, Shapley additive explanations

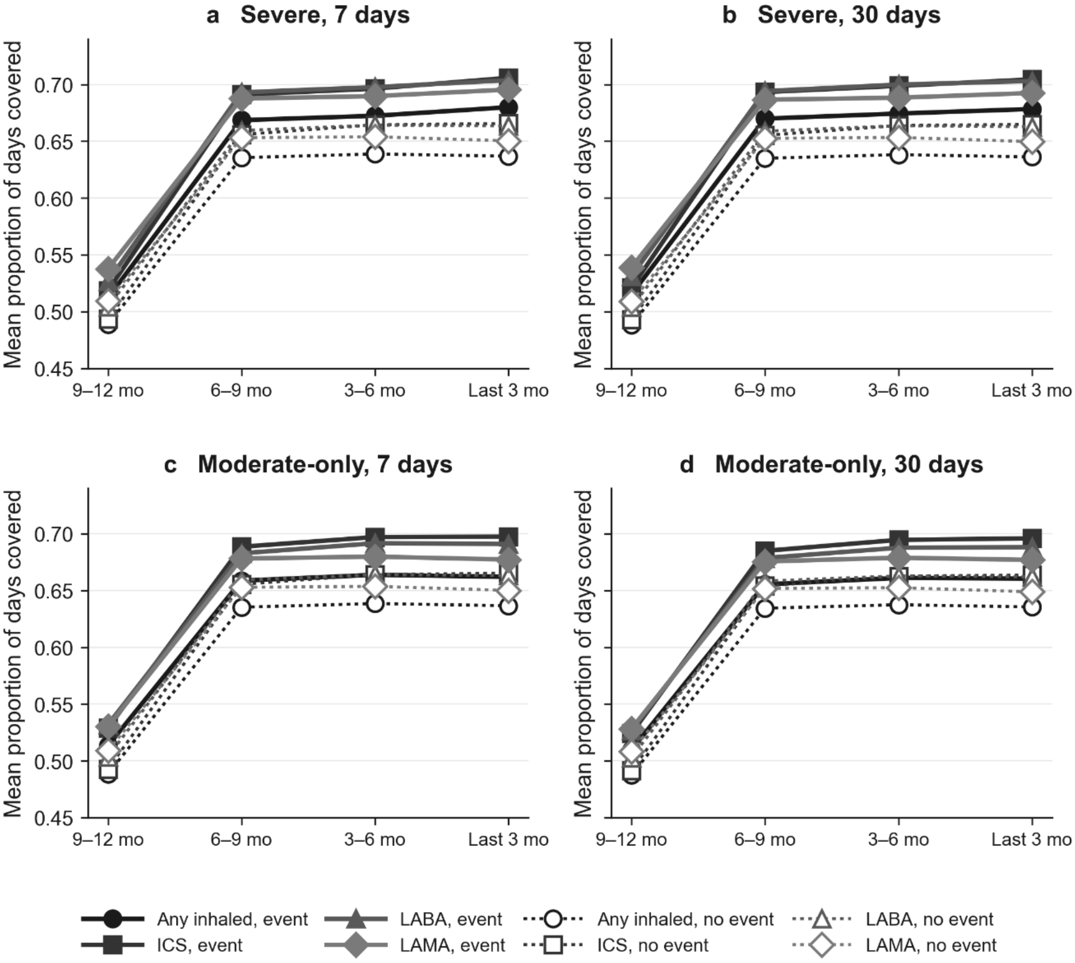


**Supplementary Figure 5. Quarterly medication adherence according to subsequent AECOPD occurrence.** Mean PDC for overall inhaled maintenance therapy and individual therapeutic components (ICS, LABA and LAMA) during the four consecutive quarters preceding the landmark date. Solid and dotted lines represent outcome-positive and outcome-negative test patient-days, respectively, among those with the corresponding expected therapy. Panels show severe AECOPD within 7 days (a) and 30 days (b), and moderate-only AECOPD within 7 days (c) and 30 days (d). Lower PDC values in the earliest quarter reflect the exclusion of medication supply from dispensings before the 12-month assessment period. AECOPD, acute exacerbation of chronic obstructive pulmonary disease; ICS, inhaled corticosteroid; LABA, long-acting $beta_2$-agonist; LAMA, long-acting muscarinic antagonist; PDC, proportion of days covered

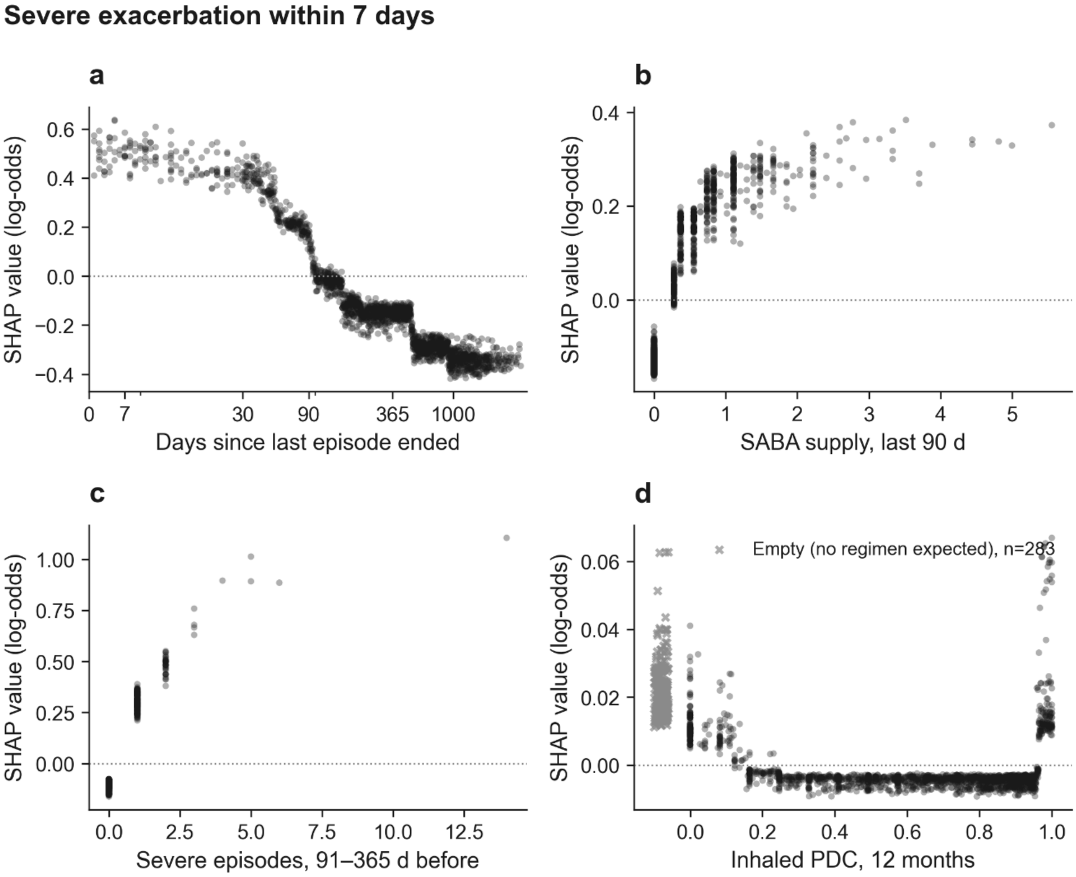


**Supplementary Figure 6. SHAP dependence plots for selected predictors of severe AECOPD within 7 days.** SHAP contributions to the model's log-odds output according to a, time since the last AECOPD episode ended (symmetric logarithmic x-axis); b, SABA supply during the preceding 90 days; c, number of severe AECOPD episodes ending 91-365 days before the landmark date; and d, overall inhaled maintenance therapy PDC during the preceding 12 months. Grey points in panel d indicate patient-days without an expected inhaled maintenance regimen. AECOPD, acute exacerbation of chronic obstructive pulmonary disease; PDC, proportion of days covered; SABA, short-acting $beta_2$-agonist; SHAP, Shapley additive explanations

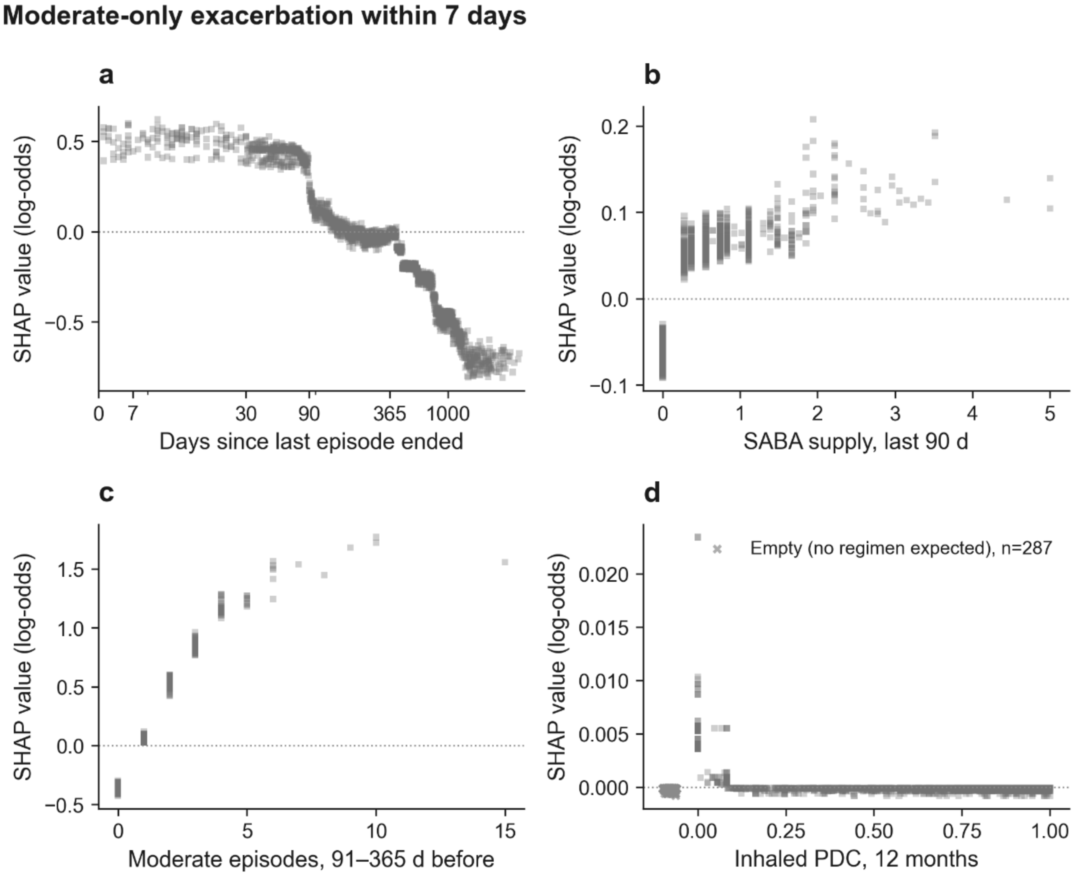


**Supplementary Figure 7. SHAP dependence plots for selected predictors of moderate-only AECOPD within 7 days.** SHAP contributions to the model's log-odds output according to a, time since the last AECOPD episode ended (symmetric logarithmic x-axis); b, SABA supply during the preceding 90 days; c, number of moderate AECOPD episodes ending 91-365 days before the landmark date; and d, overall inhaled maintenance therapy PDC during the preceding 12 months. Grey points in panel d indicate patient-days without an expected inhaled maintenance regimen. AECOPD, acute exacerbation of chronic obstructive pulmonary disease; PDC, proportion of days covered; SABA, short-acting beta$_2$-agonist; SHAP, Shapley additive explanations

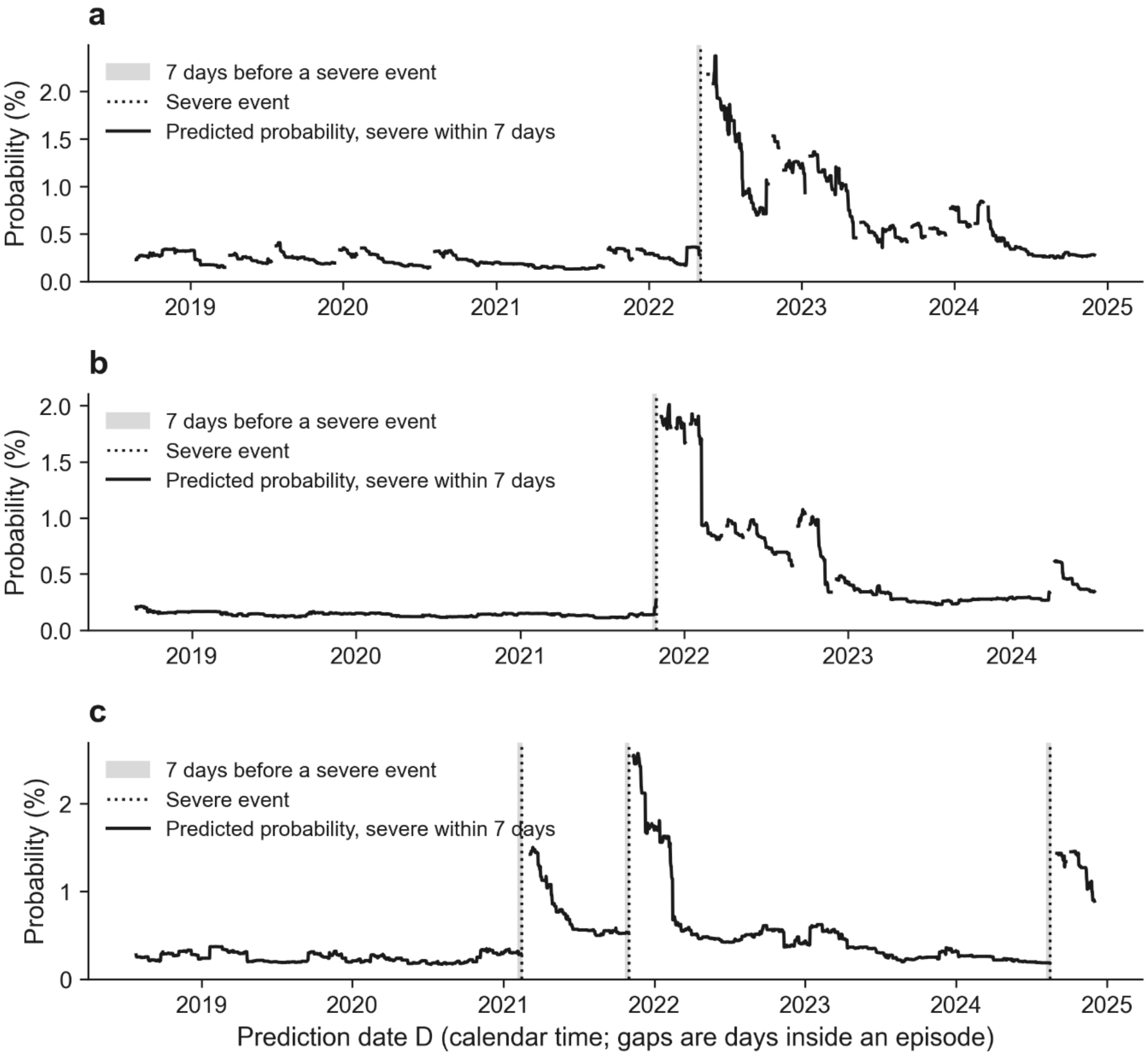



**Supplementary Figure 8. Illustrative individual risk trajectories for severe AECOPD within 7 days.** Daily predicted 7-day risks of severe AECOPD over time for three randomly selected patients from the test dataset. Shaded areas indicate the seven days preceding a severe AECOPD event, and dotted vertical lines indicate event dates. AECOPD, acute exacerbation of chronic obstructive pulmonary disease
